# Sleep physiology and glucose dynamics across thousands of nights

**DOI:** 10.64898/2026.12.02.26369521

**Authors:** Sarah Kohn, Hagai Rossman, David Krongauz, Anastasia Godneva, Adina Weinberger, Eran Segal, Smadar Shilo

**Affiliations:** Department of Computer Science and Applied Mathematics, Weizmann Institute of Science, Rehovot, Israel; Mohamed bin Zayed University of Artificial Intelligence, Abu Dhabi, United Arab Emirates; Pheno.AI, Tel-Aviv, Israel; Gray Faculty of Medical and Health Sciences, Tel Aviv University, Tel-Aviv, Israel; The Jesse Z and Sara Lea Shafer Institute for Endocrinology and Diabetes, National Center for Childhood Diabetes, Schneider Children’s Medical Center of Israel, Petah Tikva, Israel

## Abstract

Sleep is considered a modifiable determinant of glycaemic health, yet its night-by-night coupling with glucose in daily life has not been examined at scale. Using 13,395 nights of home sleep monitoring with continuous glucose monitoring in 5,565 adults without diabetes from the Human Phenotype Project, we tested associations between 557 sleep and 93 glucose features across three timescales. The main finding was a temporal asymmetry: within individuals, sleep was associated with next-day glucose for 908 feature pairs, whereas daytime glucose was associated with the following night’s sleep for only one. Same-night associations were dominated by autonomic physiology rather than sleep architecture: on nights with higher-than-usual heart or breathing rate, glucose was higher. Overnight, glucose tracked the sleep cycle, rising in deep sleep and falling in rapid eye movement sleep despite its higher heart rate. Same-night and within-night findings replicated directionally with a consumer smartwatch. Sleep more often preceded day-to-day variation in glucose than followed it, highlighting sleep monitoring as a complementary window onto daily glucose regulation.

## Introduction

Sleep is increasingly recognised as a determinant of metabolic health, alongside diet and physical activity. In prospective cohorts, short and long sleep duration, poor sleep quality and irregular sleep duration are each associated with a higher incidence of type 2 diabetes^1–3^, and obstructive sleep apnoea, common in middle-aged adults^4^, is associated with abnormal glucose metabolism and the later development of type 2 diabetes^5^. Experimental studies support a causal contribution. Restricting sleep in healthy volunteers, even for a single night, impairs glucose tolerance and insulin sensitivity^6–8^; suppressing slow-wave sleep without shortening sleep has a similar effect^9^; and intermittent hypoxia, the hallmark of sleep apnoea, raises circulating glucose^10^. In individuals with sleep apnoea, withdrawing continuous positive airway pressure (CPAP) raises nocturnal glucose, free fatty acids and cortisol within a single night^11^, whereas full-night CPAP improves glucose tolerance in prediabetes^12^. Sleep is therefore regarded as a modifiable determinant of glycaemic health, yet most of this evidence comes from laboratory studies and between-person comparisons, and how sleep and glucose relate night by night in daily life, in people without diabetes, remains poorly characterized.

Glucose regulation also changes during sleep itself. Despite the overnight fast, glucose in healthy adults remains stable or falls during the night, as glucose utilisation by the brain and the periphery declines^13–15^, most markedly in slow-wave sleep^16^ and shows a variable rise towards morning, the dawn phenomenon, which reflects counterregulatory hormone secretion and is more pronounced in diabetes^15,17,18^. Glucose may also change across the sleep cycle. Cerebral glucose use falls by about 40% in slow-wave sleep but returns to waking levels in rapid eye movement (REM) sleep^16^, and sympathetic activity, low in non-REM sleep, rises again in REM sleep^19^. Small polysomnography studies suggest that glucose falls during REM sleep and after sleep spindles and rises after slow oscillations and awakenings^20,21^, although differences between stages can be small^22^. Apnoeas, which are concentrated in REM sleep, add an intermittent stressor, and their severity in REM sleep has been associated with poorer glycaemic control in type 2 diabetes^23^. Whether glucose follows the sleep cycle in daily life, beyond the overall overnight course, has not been tested at scale.

Continuous glucose monitoring (CGM) makes it possible to follow glucose at high temporal resolution in free-living individuals, and has shown that glycaemia in people without diabetes is more dynamic than occasional measurements suggest^24–27^. In the PREDICT study, poorer sleep efficiency and later sleep timing were associated with higher glycaemic responses to standardised meals, both between and within individuals^28^; in adults with overweight or obesity monitored by wrist actigraphy for 14 days, higher sleep efficiency was associated with lower next-day glucose, and higher daytime glucose with less efficient sleep the following night^29^. Long-term trajectories of insufficient sleep and late sleep onset were associated with greater glycaemic variability^30^. These studies relied on actigraphy or self-report, without sleep staging or respiratory and autonomic signals. The existing evidence leaves several questions unresolved. Most of it comes from comparisons between individuals which combine stable differences, such as adiposity, age or susceptibility to sleep apnoea, with the coupling of sleep and glucose within an individual; the associations in the two levels can differ in size and even in direction^31–33^. The direction of the relationship is unresolved: a poor night may raise glucose the next day, but higher daytime glucose may also disturb the following night^29^, and separating the two requires repeated, time-ordered measurements of both in the same people. It is also not known whether, outside the laboratory, glucose follows the sleep cycle and respiratory events on a timescale of minutes, as small studies suggest^20,21,34^. These questions are increasingly relevant in practice. Consumer smartwatches now estimate sleep stages, pulse, oxygen saturation and breathing rate^35,36^ and sleep apnoea screening has been authorised on at least one device^37^. CGMs are also available without prescription in some countries^38^; and whether such devices capture the sleep–glucose coupling seen with clinical-grade sleep testing is unknown.

The Human Phenotype Project (HPP) is a prospective cohort of relatively healthy adults, who undergo repeated deep phenotyping, including CGM, home sleep apnoea testing, anthropometry, blood tests, diet and lifestyle logging, and multi-omic profiling^39,40^. In this cohort, CGM has shown that glucose dynamics in people without diabetes are heterogeneous and can be grouped into distinct patterns^24,26^, that fasting glucose varies substantially within individuals from day to day^27^, and that CGM-derived measures relate to cardiometabolic phenotypes and to future metabolic disease^41,42^. Home sleep apnoea testing in the same participants has yielded a large multi-night dataset of sleep and respiratory signals^43^ and a phenome-wide map of sleep characteristics, linking sleep to cardiometabolic, hormonal and other traits^44^. These studies, however, related sleep averaged over several nights to glucose averaged over the monitoring period, across individuals^41,44^.

Here, we used data collected in the HPP, in which participants wore a CGM during home sleep apnoea testing, comprising 13,395 nights from 5,565 adults without diabetes, with 557 sleep features, spanning timing, architecture, oxygenation, respiratory events, heart rate and pulse rate variability, recorded alongside 93 CGM-derived glucose features. We examined sleep–glucose associations at three timescales: between and within persons on the same night; across consecutive days and nights, with cross-lagged models that test temporal order in both directions; and within the night, by aligning glucose to sleep cycles, sleep-stage bouts and respiratory events and attributing short-term changes in glucose to the preceding sleep physiology. Finally, we tested which findings replicate with a consumer smartwatch worn alongside CGM in a subcohort. Our findings indicate that, in adults without diabetes, sleep influences the next day’s glucose more than daytime glucose influences the following night’s sleep. Nights on which a person’s heart rate or breathing rate is higher than usual are accompanied by higher overnight glucose, and these physiological measures track glucose more closely than the sleep stages do. Within the night, glucose rises in deep sleep and dips in REM sleep. Because heart rate, breathing rate and sleep stages can be recorded with consumer devices, combined sleep and glucose monitoring could help clinicians interpret overnight CGM traces and identify sleep-related targets for improving glycaemic health.

## Results

### Cohort characteristics

We analysed data obtained from 5,565 participants of the Human Phenotype Project (HPP) who underwent home sleep apnoea testing (HSAT) with the WatchPAT™ 300 by ZOLL Itamar device, while wearing a FreeStyle Libre Pro Flash CGM device (CGM; Fig. 1 and Table 1). The cohort was restricted to the adults aged 40–70 years without diabetes diagnosis or use of glucose-lowering medication (Methods and Extended Data Fig. 1). The 5,565 participants had a mean age of 51.1 ± 7.1 years and a mean body mass index (BMI) of 25.6 ± 3.9 kg/m^2^, and 52.1% (2,902) were female. In total, 13,395 nights of sleep monitoring (median 3 nights per participant, Methods) were paired with a median of 13.6 days of CGM per participant. Mean glucose was 95.6 ± 10.8 mg/dL, mean glucose management indicator (GMI) was 5.60 ± 0.26% and mean HbA1c was 5.26 ± 0.28%; 18.5% of participants had a peripheral apnoea–hypopnoea index (pAHI) of 15 events/h or more. Study design is illustrated in Fig. 1a.

**Fig. 1.**
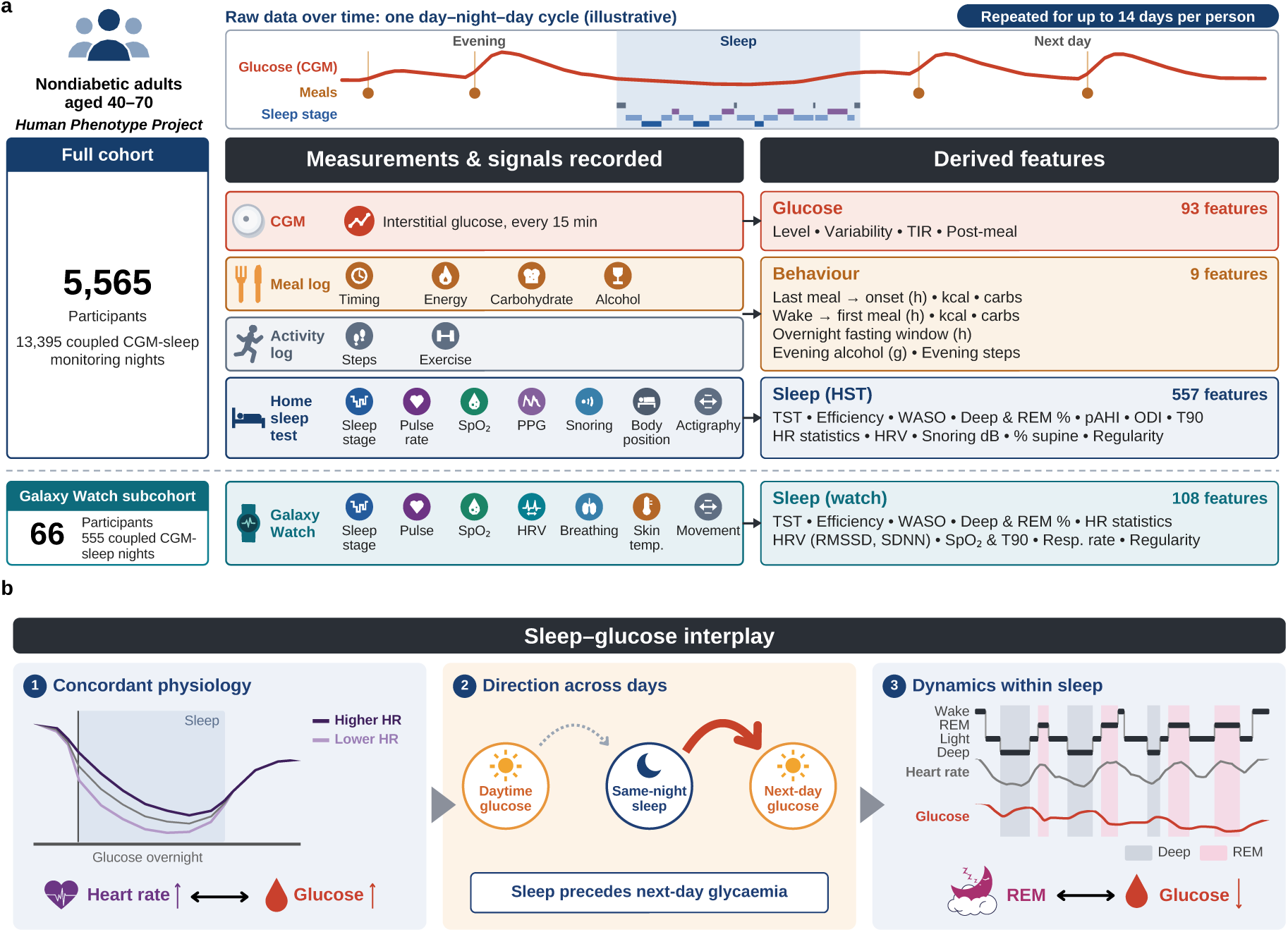
Study design and main findings. a, Study design. b, The main findings at three timescales. 1, Same night: on nights with a higher heart rate than usual, nocturnal glucose is higher, and sleep and glucose are associated both between and within persons (Fig. 2). 2, Night to next day: within persons, sleep on night t predicts glucose on day t + 1 (908 of 38,263 feature pairs significant), whereas glucose on day t is associated with that night’s sleep for only 1 of 38,194 pairs (Fig. 3). 3, Within the night: glucose rises in deep sleep and falls in REM sleep; across nights glucose rises with heart rate, but in REM sleep heart rate is high while glucose is low (Fig. 4). Traces in b are schematic. carbs, carbohydrate; CGM, continuous glucose monitoring; dB, decibels; HR, heart rate; HRV, heart-rate variability; HST, home sleep test; kcal, kilocalories; ODI, oxygen desaturation index; pAHI, peripheral apnoea–hypopnoea index; PPG, photoplethysmography; REM, rapid eye movement; Resp. rate, respiratory (breathing) rate; RMSSD, root mean square of successive differences between heartbeats; SDNN, standard deviation of normal-to-normal intervals; SpO_2_, peripheral oxygen saturation; T90, time with SpO_2_ below 90%; temp., temperature; TIR, time in range; TST, total sleep time; WASO, wake after sleep onset.

**Table 1.** Characteristics of the study cohort. Sleep values are each participant’s mean over their monitored nights; glucose values are computed over the whole CGM monitoring period (for the 91 participants who wore more than one sensor, the sensor covering most of their nights). Derived features are those entering the between-person analyses (in brackets, the number defined for a single night or day, and entering the within -person analyses). The sample size used by each analysis is shown in Extended Data Fig. 1. BMI, body mass index; CGM, continuous glucose monitoring; IQR, interquartile range; pAHI, peripheral apnoea–hypopnoea index; REM, rapid eye movement; SpO_2_, oxygen saturation.

| **Characteristic** | **All (n = 5,565)** | **Men (n = 2,663)** | **Women (n = 2,902)** |
|---|---|---|---|
| Participants, n | 5,565 | 2,663 (47.9%) | 2,902 (52.1%) |
| Age, mean ± s.d. (years) | 51.1 ± 7.1 | 50.6 ± 7.0 | 51.5 ± 7.2 |
| BMI, mean ± s.d. (kg/m<sup>2</sup>) | 25.6 ± 3.9 | 26.1 ± 3.6 | 25.1 ± 4.0 |
| **Sleep monitoring (HSAT)** |  |  |  |
| Nights, n | 13,395 | 6,462 | 6,933 |
| Nights per participant, median (IQR) | 3 (2–3) | 3 (2–3) | 3 (2–3) |
| Total monitoring time, h | 91,992 | 43,829 | 48,163 |
| **Glucose monitoring (CGM)** |  |  |  |
| Days, n | 70,734 | 33,608 | 37,125 |
| Monitoring days per participant, median (IQR) | 13.6 (12.3–13.9) | 13.7 (12.3–13.9) | 13.6 (12.3–13.9) |
| Total monitoring time, h | 1,698,434 | 806,983 | 891,451 |
| **Sleep, participant mean over nights** |  |  |  |
| Total sleep time, mean ± s.d. (h) | 6.06 ± 1.13 | 5.94 ± 1.11 | 6.17 ± 1.15 |
| Sleep efficiency, mean ± s.d. (%) | 88.4 ± 5.7 | 87.8 ± 5.8 | 88.9 ± 5.5 |
| Sleep latency, median (IQR) (min) | 14.7 (11.0–18.2) | 14.8 (11.2–18.3) | 14.5 (10.8–18.0) |
| Deep sleep, mean ± s.d. (% of sleep) | 17.9 ± 4.5 | 17.7 ± 4.5 | 18.1 ± 4.4 |
| REM sleep, mean ± s.d. (% of sleep) | 24.0 ± 6.2 | 23.4 ± 6.2 | 24.5 ± 6.1 |
| pAHI, median (IQR) (events/h) | 6.4 (3.0–12.4) | 8.7 (4.5–15.4) | 4.6 (2.3–9.3) |
| pAHI ≥ 15 events/h, n (%) | 1,023 (18.5%) | 686 (25.9%) | 337 (11.7%) |
| Mean SpO<sub>2</sub>, mean ± s.d. (%) | 95.2 ± 1.1 | 95.0 ± 1.0 | 95.4 ± 1.1 |
| Heart rate during sleep, mean ± s.d. (bpm) | 59.7 ± 7.7 | 57.4 ± 7.4 | 61.8 ± 7.4 |
| **Glucose, over the monitoring period** |  |  |  |
| Mean glucose, mean ± s.d. (mg/dL) | 95.6 ± 10.8 | 97.1 ± 11.1 | 94.1 ± 10.4 |
| Coefficient of variation, mean ± s.d. (%) | 15.6 ± 3.5 | 15.4 ± 3.5 | 15.8 ± 3.4 |
| Time in range 70–180 mg/dL, median (IQR) (%) | 98.2 (94.0–99.6) | 98.6 (95.1–99.7) | 97.8 (93.0–99.4) |
| Time above 140 mg/dL, median (IQR) (%) | 1.1 (0.3–2.9) | 1.2 (0.3–3.3) | 1.0 (0.2–2.6) |
| Time below 70 mg/dL, median (IQR) (%) | 1.6 (0.2–5.9) | 1.1 (0.1–4.7) | 2.1 (0.4–6.9) |
| HbA1c, mean ± s.d. (%) [n with a value] | 5.26 ± 0.28 [880] | 5.26 ± 0.28 [458] | 5.26 ± 0.28 [422] |

Men and women differed most in sleep-disordered breathing and heart rate (Supplementary Fig. 1). Men had a higher pAHI (median 8.7 versus 4.6 events/h; pAHI ≥ 15 events/h in 25.9% versus 11.7%; Table 1) and a lower heart rate during sleep (median 57.0 versus 61.3 bpm). Women slept longer (median 6.30 versus 6.04 h) and more efficiently, with more REM sleep, higher mean SpO_2_ and lower mean glucose, but these differences were small (rank-biserial |r| ≤ 0.18). Sleep latency and HbA1c did not differ (q ≥ 0.12).

### Sleep and glucose are associated between and within persons among healthy adults

We first mapped the associations between sleep and glucose at two levels, using the features that can be computed on a single night, 538 of the 557 sleep features and 45 of the 93 CGM features, so that the two levels could be compared pair by pair (Fig. 2a,b). Between persons, comparing participants’ average sleep with their glucose over the whole sensor wear and adjusting for age, sex and BMI, 7,483 of 24,210 feature pairs (31%) were significant across 4,786 participants (Fig. 2a). Between-person associations can, however, still reflect stable characteristics other than age, sex and BMI, and are not necessarily the same within a person^31–33^. Repeated sleep tests during CGM wear (median 3 nights per participant) also enabled within-person comparisons, in which each participant serves as their own control. Within persons, we compared each night with the participant’s own average, adjusting for the timing, energy and carbohydrate content of the last meal before sleep, evening alcohol, the value of the same glucose feature on the preceding day (for example, the preceding day’s mean glucose when the outcome was mean nocturnal glucose), and calendar and device effects. In this comparison, 5,568 pairs (23%) were significant (median 8,330 nights from 3,311 participants per pair; Fig. 2b, Extended Data Fig. 2). Effects were small at both levels (|*ρ*| up to 0.26 between and 0.22 within persons). Although fewer pairs were significant within persons, the strongest within-person associations were larger: 719 within-person pairs exceeded |*ρ*| = 0.1, against 446 between persons.

**Fig. 2.**
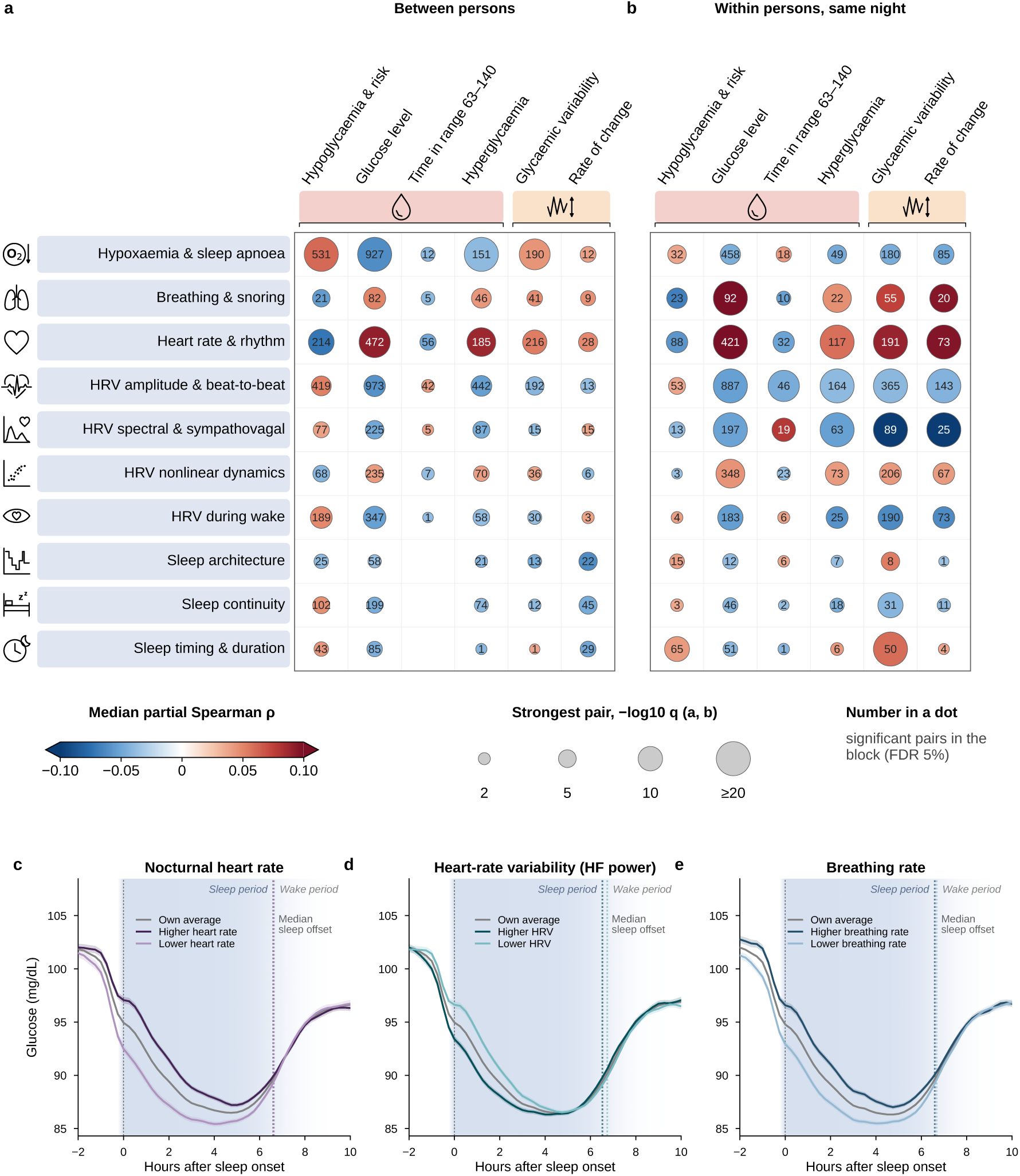
Sleep and glucose are associated between and within persons, and nocturnal glucose is higher on nights with higher heart rate, lower pulse rate variability or faster breathing than usual. **a**, Between persons: associations between sleep feature families (538 features in 48 clusters, grouped into 10 families) and 6 CGM clusters (45 features) across 4,786 participants, using visit-mean sleep and whole-sensor CGM, adjusted for age, sex and BMI; 7,483 of 24,210 feature pairs (31%) are significant. **b**, Within persons on the same night, with person-mean centring and adjustment for day of week, CGM sensor day, HSAT night index, the last meal before sleep (timing, energy and carbohydrate), the same CGM feature on the preceding day and evening alcohol; median 8,330 nights from 3,311 participants per feature pair, and 5,568 of 24,210 pairs (23%) are significant. In **a** and **b**, each cell pools all feature pairs of one sleep family (rows) and one CGM cluster (column, see Extended Data Fig. 2 for the full list of tested features); dot area shows −log_10_ q of the group’s strongest pair, the number inside is the count of significant pairs, and colour shows the median partial Spearman *ρ* of the significant pairs, with each feature oriented in the direction its family or cluster name states (Methods); an empty cell contains no significant pair. Significance is a 5% Benjamini–Hochberg false discovery rate over each full feature-level matrix. Only features measurable on a single night are shown (48 of 50 sleep and 6 of 16 CGM clusters). **c**–**e**, Glucose from 2 h before sleep onset on nights in the top third (dark shade) and bottom third (light shade) of nocturnal heart rate (**c**), high-frequency power of pulse rate variability (**d**) and breathing rate (**e**) relative to the participant’s own average, and the participants’ own average over all their nights (grey). BMI, body mass index; CGM, continuous glucose monitoring; DFA *α*, scaling exponent of detrended fluctuation analysis; HF, high frequency; HRV, heart-rate variability; REM, rapid eye movement; SpO_2_, peripheral oxygen saturation; time in range 63–140, time with glucose between 63 and 140 mg/dL; *ρ*, partial Spearman correlation coefficient.

Autonomic physiology dominated both analyses. Heart rate and heart-rate variability accounted for 63% of significant pairs between persons and 75% within persons, whereas sleep architecture, continuity, and timing and duration together accounted for only 10% and 6%, respectively. Where an association was significant at both levels (2,455 pairs), its direction agreed in 90% of cases. Heart rate was the most consistent correlate of glucose. A higher nocturnal heart rate correlated with higher glucose, more time above 140 mg/dL and less time below 70 mg/dL between persons (mean heart rate during sleep with median glucose, *ρ* = 0.10), and more strongly within persons (*ρ* = 0.18, q = 1.3 × 10^−34^; Supplementary Fig. 2), where 96% of the 421 significant pairs of heart-rate features with glucose level were positive. Faster breathing and lower high-frequency pulse rate variability, a marker of vagal activity^45^, was associated with higher and more variable glucose within persons only (breathing rate with median glucose, *ρ* = 0.17; high-frequency power with the glucose standard deviation, *ρ* = −0.18; Supplementary Fig. 2). Higher heart-rate variability amplitude was associated with lower, less variable glucose at both levels.

These associations were visible in the nocturnal glucose curve (Fig. 2c–e), which fell from about 95 mg/dL at sleep onset to a nadir of about 86 mg/dL 4–5 h into sleep. Over the first 6 h of sleep, glucose was 1.5 mg/dL above the participant’s own average on nights in their top third of heart rate and 1.7 mg/dL below it in the bottom third (+1.4 and −1.4 mg/dL for breathing rate; −0.8 and +0.9 mg/dL for high-frequency power). The difference peaked in the first 30 min of sleep (5.3 mg/dL between the heart-rate thirds) and had mostly disappeared by waking.

Interestingly, sleep apnoea severity was not associated with higher glucose once BMI was accounted for: its associations were mixed in direction, and event indices leaned towards lower glucose (respiratory disturbance index with median glucose, *ρ* = −0.11 between and −0.05 within persons). In addition, within persons, longer sleep time than usual was associated with more variable glucose (recording time with glucose range, *ρ* = 0.14). Sleep architecture and continuity contributed fewer and weaker associations within persons (49 and 111 pairs; |*ρ*| ≤ 0.10): more fragmented sleep, with more rest bouts and stage transitions, went with more variable glucose (number of rest bouts with glucose range, *ρ* = 0.10), and longer deep and REM sleep, which lengthen with total sleep, went with a wider glucose range (*ρ* = 0.07).

Within-person comparisons control for stable characteristics, but not for behaviours that vary from day to day and may affect both sleep and glucose, such as a late or large evening meal, alcohol or physical activity. We therefore adjusted the same-night within-person model reported above (Fig. 2b) for the last meal before sleep (timing, energy and carbohydrate), evening alcohol and the preceding day’s glucose (the same CGM feature over the preceding day). Compared with a model with only the base covariates on the same nights, these adjustments reduced the number of significant pairs from 6,839 to 5,568 but largely preserved their size (slope 0.83 of adjusted against unadjusted *ρ*; Supplementary Fig. 3a). Almost all of this attenuation came from the last meal (slope 0.83 for the meal alone, against 1.01 for the preceding day’s glucose and 1.00 for alcohol). On the nights with step data, further adjustment for steps in the 4 h before sleep left the associations unchanged (slope 1.00; Supplementary Fig. 3b). For heart rate, *ρ* with median glucose fell only from 0.20 in the base model to 0.18 in the adjusted model (Supplementary Fig. 2c).

When men and women were analysed separately, more between-person associations were significant in men (27% versus 10% of pairs) and more within-person associations in women (17% versus 12%; Extended Data Fig. 3). These counts are not themselves a test of a sex difference, because statistical power differed between the strata for reasons other than sex. Between persons, power depends on how much participants differ from one another: women outnumbered men (2,499 versus 2,287), but men spanned a wider range of sleep apnoea severity and hyperglycaemia (interquartile range of pAHI 4.5–15.4 versus 2.3–9.3 events/h, and of time above 140 mg/dL 0.3–3.3% versus 0.2–2.6%; Table 1 and Supplementary Fig. 1f,l), which can give more power with fewer participants. Within persons, power depends on the number of nights and on how much each person varies from night to night: women contributed more nights (median 4,335 versus 3,995 per feature pair), whereas night-to-night variation was similar in the two sexes (median within-person s.d. in women 0.98 times that in men across sleep features and 0.96 times across nocturnal glucose features). Tested pair by pair, no within-person association and 1.05% of between-person associations differed between the sexes. The largest of these differences involved heart-rate variability during wake (pulse rate variability, the beat-to-beat variation in the interval between pulses, measured over the wake periods of the recording) and glycaemic variability, which were negatively associated in men and not, or slightly positively, in women (*ρ* = −0.11 in men and 0.05 in women).

### Sleep precedes next-day glucose

Same-night associations cannot establish which comes first, sleep or glucose. We therefore used the glucose recorded on the days around each sleep test (Fig. 3a) to relate, within persons, each night’s sleep to glucose on the preceding and the next day. Each model was adjusted for the same outcome on the preceding day or night and for each participant’s mean of the predictor and of the outcome (Methods). The two directions were strongly asymmetric (Fig. 3b). Sleep on a given night was associated with glucose on the next day for 908 of 38,263 feature pairs (median 9,217 nights from 4,411 participants per pair), in 32 groups of related features (sleep family × CGM cluster) spanning 9 of the 10 sleep families (Extended Data Fig. 2). In the opposite direction, daytime glucose was associated with sleep the following night for only one of 38,194 feature pairs (median 2,604 nights from 1,975 participants per pair), in which more daytime hyperglycaemia was followed by fewer respiratory events (*ρ* = −0.10).

**Fig. 3.**
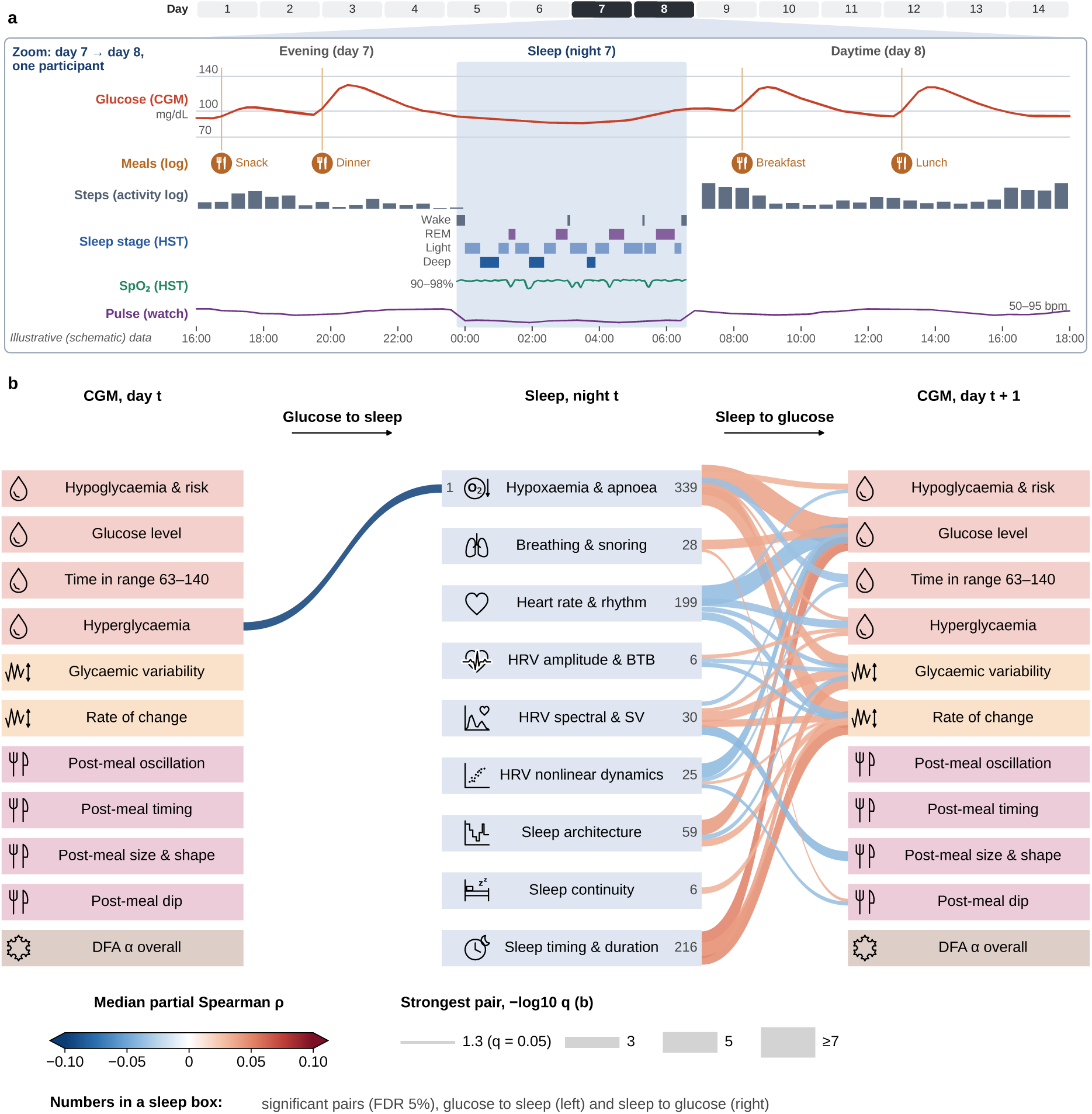
Within persons, sleep predicts next-day glucose far more often than glucose predicts the following night’s sleep. **a**, The 14-day protocol: CGM, logs and the watch record continuously, whereas the home sleep test covers 3 of the 14 nights. The zoom shows illustrative schematic data for one participant from 16:00 on day 7 to 18:00 on day 8: glucose, logged meals and steps, sleep stage and SpO_2_ from the home sleep test, and pulse from the watch. **b**, Cross-lagged within-person associations between glucose on day t (left; 11 CGM clusters computable for a single day), sleep on night t (middle; the 9 of 10 sleep families with a significant association) and glucose on day t + 1 (right), with the sleep column aligned to the night in **a**. Glucose to sleep: sleep on night t modelled on glucose on day t, adjusted for the same sleep feature on night t − 1 (median 2,604 nights from 1,975 participants per pair); 1 of 38,194 pairs is significant (hyperglycaemia to hypoxaemia and sleep apnoea, *ρ* = −0.10). Sleep to glucose: glucose on day t + 1 modelled on sleep on night t, adjusted for the same CGM feature on day t (median 9,217 nights from 4,411 participants per pair); 908 of 38,263 pairs are significant, in 32 groups of related features (sleep family × CGM cluster), 18 with a positive median *ρ*. Both directions are adjusted for age, sex, BMI, day of week, CGM sensor day, HSAT night index and each participant’s mean of the predictor and of the lagged outcome. Each link is a group with at least one significant pair; its colour shows the median *ρ* of the significant pairs, with features oriented as in Fig. 2a,b and on the same scale, and its width −log_10_ q of the group’s strongest pair. Numbers in the sleep boxes are the significant pairs, glucose to sleep (left) and sleep to glucose (right). Significance is a 5% Benjamini–Hochberg false discovery rate over each full feature-level matrix. Robustness of sleep to glucose to sample size and to food eaten before sleep is shown in Supplementary Fig. 3c,d. Panel **b** in men and in women is shown in Extended Data Fig. 4, and glucose on the day after nights with a later wake time, longer time in bed or a higher apnoea–hypopnoea index in Supplementary Fig. 4. BMI, body mass index; BTB, beat-to-beat; CGM, continuous glucose monitoring; DFA *α*, scaling exponent of detrended fluctuation analysis; HRV, heart-rate variability; HST, home sleep test; REM, rapid eye movement; SpO_2_, peripheral oxygen saturation; SV, sympathovagal; time in range 63–140, time with glucose between 63 and 140 mg/dL; *ρ*, partial Spearman correlation coefficient.

Most sleep-to-glucose associations (72%) were positive, and the largest groups of related features involved sleep timing and respiratory events. After nights on which a participant woke later or stayed in bed longer than usual, glucose the next day was higher and changed faster from hour to hour (a steeper rate of change, without a wider overall spread) (wake time with next-day median glucose, *ρ* = 0.07; 216 pairs in the sleep timing and duration family). After nights with more respiratory events, next-day glucose was higher and more variable (number of respiratory events with the 70th percentile of glucose, *ρ* = 0.07; 339 pairs in the hypoxaemia and sleep apnoea family). A higher percentage of REM sleep was also followed by higher glucose (*ρ* = 0.05). A higher nocturnal heart rate than usual, by contrast, was followed by lower glucose the next day, the opposite of its same-night association (155 of the 156 significant pairs with glucose level negative; median *ρ* = −0.04). Although significant, these next-day effects were small (Supplementary Fig. 4). Over the 14 h after waking, glucose was 0.25 mg/dL above the participant’s own average after nights in their top third of wake time and 0.28 mg/dL below it after nights in the bottom third, and time in bed showed similar differences. Apnoea severity measured by the pAHI showed no significant association (*ρ* = 0.03, q = 0.09).

We next tested whether the asymmetry could be explained by differences in sample size, evening food intake or sex. Because the glucose-to-sleep direction requires a sleep test on the preceding night as well, it rests on about a quarter of the nights. When both directions were estimated on these same nights, 30 sleep-to-glucose pairs remained significant against 1 glucose-to-sleep pair, and the sleep-to-glucose estimates were preserved (slope 1.08; Supplementary Fig. 3c). To test the role of food eaten before sleep, we restricted the analysis to nights with a meal logged in the 10 h before sleep onset and adjusted for the energy and carbohydrate eaten in the last 4 h before sleep. On these nights, 981 sleep-to-glucose pairs were significant without the adjustment and 930 with it, with unchanged effect sizes (slope 1.01; Supplementary Fig. 3d). Finally, the asymmetry held in both sexes but was weaker in women (Extended Data Fig. 4): sleep predicted next-day glucose for 417 pairs in men and 397 in women, whereas daytime glucose predicted the next night’s sleep for 2 pairs in men but 36 in women, spanning several sleep families.

### Glucose across the sleep cycle

Within the night, glucose followed the sleep cycle. In an illustrative night (Fig. 4a), glucose rose during deep-sleep bouts and fell during REM bouts, superimposed on its overall fall across the night. Across 11,735 nights from 5,244 participants, we removed each night’s trend and found that at zero lag glucose correlated positively with time in deep sleep (r = 0.082, 95% CI 0.076–0.088; Fig. 4b). At the same lag it correlated negatively with REM sleep (r = −0.066, −0.072 to −0.060) and with respiratory events (r = −0.048, −0.054 to −0.042). The deep-sleep and REM cross-correlations alternated with a period of about 90 min, the length of a sleep cycle, and for every signal the peak correlation lay outside the 95% range expected by chance, which we obtained by circularly shifting each night’s sleep series so that it no longer lined up with glucose while keeping its own temporal structure. Heart rate and wake behaved differently: each correlated most with glucose 25–30 min earlier (r = 0.083 and 0.077), so rises in glucose preceded rises in heart rate and awakenings rather than following them. Complete light → deep → REM cycles showed the same sequence (Supplementary Fig. 5e). Relative to the night’s trend, glucose rose by about 0.8% during deep sleep, when heart rate was lowest, and fell back during REM sleep, when heart rate was highest. In bouts lasting 60 min or more, glucose dipped 15 min after the start of REM sleep and 30 min after the start of a respiratory event, beyond what random placement of the bouts within the night produced (empirical *P* = 0.002 for both; Supplementary Fig. 5d).

**Fig. 4.**
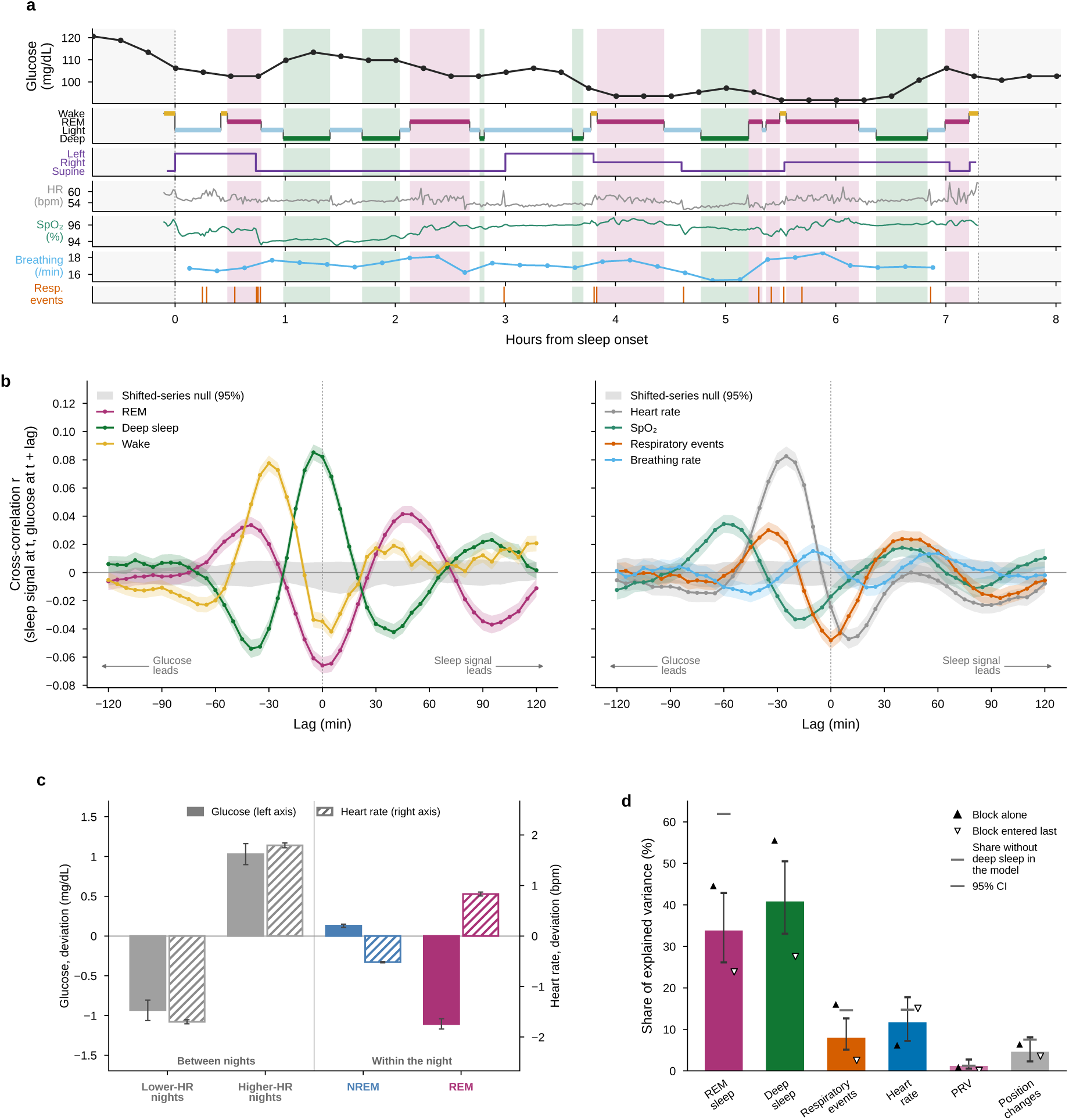
Within the night, glucose rises in deep sleep and falls in REM sleep, despite a higher heart rate. **a**, One participant’s night (sleep period 7.0 h, pAHI 1.6 events/h), from 45 min before sleep onset to 45 min after sleep offset (dotted lines): CGM glucose (readings every 15 min, shifted by the 10-min sensor lag), with deep-sleep (green) and REM (pink) bouts shaded through every row; the HSAT hypnogram; body position (1-min mode); heart rate and SpO_2_ (1-min means); breathing rate (15-min means); and vendor-scored apnoeas and hypopnoeas (ticks). **b**, Lagged cross-correlation between nocturnal glucose and sleep stages (left) or sleep physiology (right) in 5-min lag steps (11,735 nights from 5,244 participants): each in-sleep CGM reading was paired with the sleep signal over the 15 min ending k minutes earlier, rebuilt from the 1-min HSAT recorded signals. For each night, glucose and each sleep signal were detrended; positive lags mean that the sleep signal leads glucose. Lines are participant-averaged correlations, and grey bands the 95% range expected by chance, from sleep series circularly shifted within the night (Methods). **c**, Glucose (filled bars, left axis) and heart rate (hatched bars, right axis), with 95% participant-bootstrap CIs. Left of the vertical line (grey): nights with a lower or higher heart rate than the participant’s own average, where glucose follows heart rate. Right: NREM and REM sleep within the night, as deviations from the night’s mean, where the pattern reverses: REM sleep has a higher heart rate but lower glucose, also after adjustment for time of night (Wilcoxon P < 0.001; Methods). **d**, Shapley decomposition of the change in glucose over the next 15 min: each bar is a predictor group’s share of the explained variance, and the bars sum to 100% (Methods). Position changes are a negative control. Triangles show a group’s share when fitted alone (black) or entered last (white); grey dashes show the model without deep sleep. The 30-min horizon is in Supplementary Fig. 5f. Bands and error bars in **b** and **d** are 95% CIs from 1,000 participant-bootstrap resamples. Sleep stages are derived from HSAT signals (peripheral arterial tonometry, oximetry and actigraphy), without EEG. bpm, beats per minute; CGM, continuous glucose monitoring; CI, confidence interval; EEG, electroencephalography; HR, heart rate; NREM, non-rapid eye movement; pAHI, peripheral apnoea–hypopnoea index; PRV, pulse rate variability; REM, rapid eye movement; Resp. events, respiratory events (apnoeas and hypopnoeas); SpO_2_, peripheral oxygen saturation.

This within-night pattern runs against the across-night association with heart rate (Fig. 4c). Across nights, glucose rose by 0.56 mg/dL (95% CI 0.49–0.63) for each beat per minute by which a participant’s heart rate exceeded their own average. On nights in the upper half of heart rate, heart rate was 1.79 bpm and glucose 1.03 mg/dL above the participant’s average, against −1.70 bpm and −0.93 mg/dL on nights in the lower half (Fig. 4c). Within the night, the relationship reversed in REM sleep. Heart rate in REM sleep was 0.83 bpm above the night’s mean, yet glucose was 1.11 mg/dL below it, 1.57 mg/dL (95% CI 1.50–1.63) lower than the across-night relation predicted for that heart rate. In NREM sleep, heart rate was 0.52 bpm lower and glucose 0.13 mg/dL higher than the night’s mean (5,234 participants). REM sleep concentrates late in the night, when glucose is lowest, so we repeated the comparison after adjusting for time since sleep onset. REM heart rate remained higher (+1.26 bpm) and REM glucose lower (−0.23 mg/dL) than the night’s mean (Wilcoxon *P* < 0.001 for both REM–NREM differences). A higher heart rate therefore marks a night with higher glucose, whereas within the night, REM sleep is accompanied by lower glucose despite its higher heart rate.

### What predicts short-term nocturnal glucose change

To compare these signals directly, we modelled the change in glucose over the next 15 min from the preceding sleep physiology, in 237,052 in-sleep windows from 5,241 participants (Fig. 4d). Each night’s mean, the time-of-night trend and the wake fraction of the window were removed first, and the explained variance was decomposed into Shapley values^46^. Autonomic and respiratory measures during sleep explained only a small part of short-term glucose change (partial *R*^2^ = 0.0046). Within that part, sleep stage dominated: deep sleep accounted for 40.8% (95% CI 33.0–50.5) and REM sleep for 33.8% (26.2–42.9) of the explained variance, together three-quarters. By comparison, heart rate accounted for 11.7% (7.2–17.7), respiratory events for 8.0% (5.1–12.6) and pulse rate variability for 1.1%. Position changes, included as a negative control, accounted for 4.6% (2.3–8.1). Deep and REM sleep each kept a substantial share when entered last (27.6% and 23.8%), so each carries information beyond the other, and without deep sleep in the model REM sleep alone accounted for 62%. Heart rate explained more when entered last (15.1%) than alone (6.1%), so its contribution is separate from that of sleep stage. Over a 30-min horizon the shares were similar (REM sleep 36.8%, deep sleep 38.4%; Supplementary Fig. 5f).

### Replication with a consumer smartwatch

Finally, we asked whether a consumer smartwatch reproduces these findings. In a subcohort, 66 participants wore a smartwatch (Galaxy Watch 7, Samsung Electronics; data exported via Samsung Health) alongside the CGM for up to 14 days (555 nights; Fig. 5). On nights recorded by both devices, the watch agreed closely with the HSAT (WatchPAT™) on sleeping pulse (*ρ* = 0.99 between participants’ means; Supplementary Fig. 6a) and moderately on sleep time and recording time (*ρ* = 0.66 and 0.64), but only weakly on sleep stages, mean SpO_2_, sleep efficiency and wake after sleep onset (*ρ* = 0.07–0.41; Supplementary Fig. 6). We therefore tested only the 16 watch sleep features whose within-person agreement with their HSAT counterpart was at least 0.5 (Methods).

**Fig. 5.**
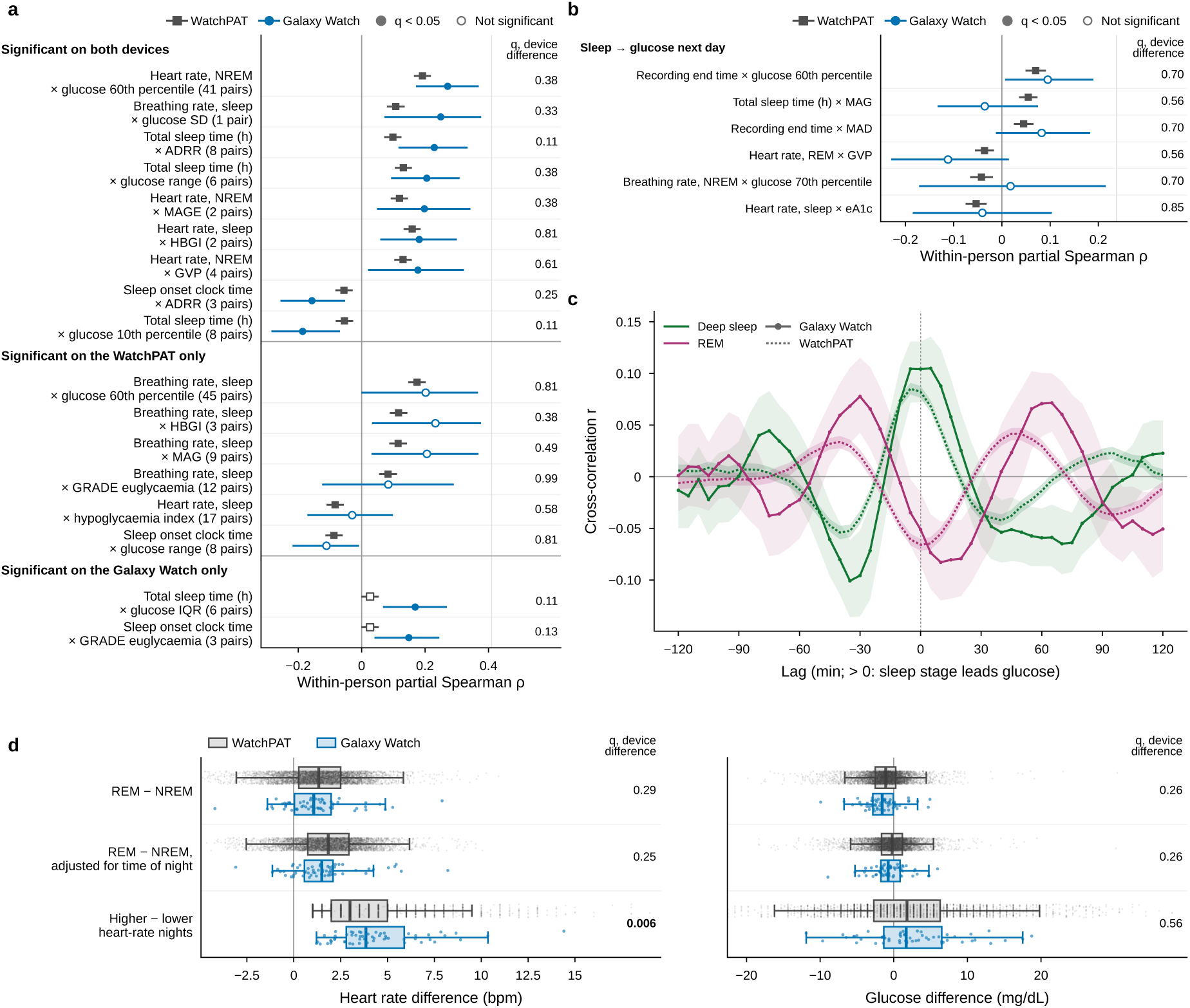
With a consumer smartwatch, same-night associations, the REM and deep-sleep pattern and the REM heart-rate–glucose contrast replicate, but the cross-lagged associations do not. Samsung Galaxy Watch subcohort: 66 participants (37 men, 29 women; 555 nights) wore a CGM sensor and a Galaxy Watch together (Methods; Extended Data Fig. 1). In **a** and **b**, only smartwatch sleep features that agree with their HSAT counterpart (within-person *ρ* ≥ 0.5; 16 features) are tested (Methods; Supplementary Fig. 6). **a**, Same-night within-person associations on the HSAT (squares; the Fig. 2b sample) and on the Galaxy Watch (circles; 172–404 nights from 39–59 participants per pair), both with the Fig. 2b model. On the smartwatch, 75 of 547 feature pairs are significant, 72 of them also on the HSAT. Each row is one sleep-feature cluster × CGM-feature cluster combination with at least one significant pair, shown by its strongest pair (smallest q) and labelled with the number of significant pairs it contains. Rows run from the largest to the smallest *ρ*. A filled marker means the pair is significant on that device and an open one that it is not. Bars are 95% CIs (Methods). The right-hand column gives, for each row, the q value for a difference between the HSAT and Galaxy Watch *ρ* (Methods); no row differs between devices (q ≥ 0.11). **b**, The same comparison for the cross-lagged associations of Fig. 3b: the sleep night t to glucose day t + 1 groups significant on the HSAT that the smartwatch measures with an agreeing feature. Each row is one lead pair, drawn with the HSAT estimate (squares) and the Galaxy Watch estimate (circles; 186–428 nights from 46– 63 participants per pair) and CIs as in **a**. No cross-lagged pair is significant on the smartwatch in either direction (0 of 960 glucose-to-sleep and 0 of 982 sleep-to-glucose pairs), so the smartwatch does not reproduce the cross-lagged associations; but none differs between devices (q ≥ 0.56). **c**, Lagged cross-correlation between nocturnal glucose and the time spent in deep (green) and REM sleep (pink) in the preceding 15 min, as in Fig. 4b; positive lags mean the sleep stage comes first. Galaxy Watch, solid lines (486 nights from 66 participants); HSAT, dotted lines; bands, 95% CIs (Methods). At lag 0, r = +0.10 for deep sleep and −0.05 for REM sleep on the watch, against +0.08 and −0.07 on the HSAT, and the devices do not differ (q ≥ 0.27; Methods); the watch curves oscillate with a shorter period and differ from the HSAT at some lags further from 0. **d**, The heart-rate and glucose contrast of Fig. 4c on both devices: each participant’s paired difference in heart rate (left) and glucose (right) between REM and NREM sleep, the same after adjusting for time since sleep onset, and between nights with higher and lower sleeping heart rate (HSAT, grey; Galaxy Watch, blue; boxes, median and IQR; whiskers, 1.5 × IQR; Methods). The right-hand column gives the q value for a difference between devices (Methods); the devices differ only in the heart-rate difference between the night halves (q = 0.006), which is set by the split. On the watch, REM sleep has a higher heart rate (+1.06 bpm) but lower glucose (−1.57 mg/dL) than NREM sleep, against +1.33 bpm and −1.08 mg/dL on the HSAT; the glucose difference shrinks after time adjustment on both devices. Glucose is higher on higher-heart-rate nights on both devices (+1.68 and +1.80 mg/dL). One participant’s Galaxy Watch night is shown in Supplementary Fig. 7. In **a** and **b**, significance is Benjamini–Hochberg q < 0.05 within each model (Methods). ADRR, average daily risk range; bpm, beats per minute; CGM, continuous glucose monitoring; CI, confidence interval; eA1c, estimated HbA1c; GRADE, glycaemic risk assessment diabetes equation; GVP, glycaemic variability percentage; HBGI, high blood glucose index; HRV, heart-rate variability; IQR, interquartile range; MAD, median absolute deviation; MAG, mean absolute glucose change; MAGE, mean amplitude of glycaemic excursions; NREM, non-rapid eye movement; REM, rapid eye movement; SD, standard deviation; SpO_2_, peripheral oxygen saturation; *ρ*, partial Spearman correlation coefficient.

Same-night within-person associations were directionally consistent on the smartwatch. On the watch, 75 of 547 feature pairs were significant, 72 of them also on the HSAT (Fig. 5a). All 17 groups of related features shown had the same direction on both devices, and none differed between devices (q ≥ 0.11). For the nine pairs significant on both, the watch partial correlations were 1.1–3.4 times larger in magnitude than the HSAT ones. As on the HSAT, the strongest replicated associations involved heart rate and breathing: on nights with a higher heart rate in NREM sleep or faster breathing than usual, glucose was higher and more variable. Longer sleep was associated with a wider glucose range and higher glycaemic risk indices. However, the cross-lagged associations did not replicate: no pair was significant on the watch in either direction (0 of 960 glucose-to-sleep and 0 of 982 sleep-to-glucose pairs; Fig. 5b). For the six sleep-to-glucose groups that the watch could measure with an agreeing feature, 4 had the same sign on both devices; the other 2 had opposite signs, but both estimates were close to zero on each device (|*ρ*| ≤ 0.06), and none of the six differed significantly between devices (q ≥ 0.56). Notably, the watch estimates rested on 186–428 nights per pair, against a median of 9,217 on the HSAT, and their confidence intervals were correspondingly wide.

The within-night findings were also directionally consistent. At zero lag, glucose correlated positively with deep sleep and negatively with REM sleep on the watch (r = 0.10, 95% CI 0.07 to 0.13, and r = −0.05, −0.09 to −0.02), as on the HSAT (r = 0.08 and −0.07), and the two cross-correlations alternated in the same way on both devices (Fig. 5c). The REM heart-rate–glucose contrast also replicated (Fig. 5d). On the watch, REM sleep had a higher heart rate than NREM sleep (+1.06 bpm, 95% CI 0.64–1.48) but lower glucose (−1.57 mg/dL, −2.25 to −0.89), against +1.33 bpm and −1.08 mg/dL on the HSAT. After adjustment for time since sleep onset, the REM glucose difference was smaller on both devices but persisted (−0.76 mg/dL on the watch, *P* = 0.028; −0.21 mg/dL on the HSAT). Across nights, glucose was higher on nights with a higher heart rate on both devices (+1.68 mg/dL on the watch, *P* = 0.0066; +1.80 mg/dL on the HSAT).

## Discussion

This study paired high-resolution sleep and glucose measurements at scale: home sleep apnoea testing, capturing sleep stages, heart rate, breathing and oxygenation, was recorded alongside continuous glucose monitoring over 13,395 nights in 5,565 adults without diabetes. This allowed us to examine sleep and glucose dynamics across nights, from one night to the next day, and within the night. Sleep was followed by changes in next-day glucose far more often than glucose was followed by changes in sleep. Nights on which a person’s heart rate or breathing rate exceeded their usual level had higher nocturnal glucose, and these cardiorespiratory measures were more closely related to glucose than sleep architecture. These associations were small but robust across sensitivity analyses, and their direction was consistent on a consumer smartwatch.

The temporal asymmetry between glucose and sleep is our main finding. Sleep was associated with next-day glucose for 908 feature pairs, whereas daytime glucose was associated with the following night’s sleep for one, and the asymmetry persisted when both directions were estimated on the same nights and after adjustment for food eaten before sleep. Recent free-living studies that combined CGM with actigraphy or consumer devices have reported mixed results: in adults with overweight or obesity, sleep efficiency and glucose were associated in both directions^29^; in adolescents, longer sleep was followed by higher next-day glucose, and greater daytime glucose variability by shorter sleep^47^; and in university students, night-to-night variation in sleep did not affect next-day glucose^48^. Our participants had normal glucose tolerance, so daytime glucose varied over a narrow range, and the glucose-to-sleep direction rested on about a quarter of the nights; both reduce the power to detect an effect of glucose on sleep. Within this range, however, our data indicate that sleep is more likely to precede changes in glucose than to follow them. The asymmetry was weaker in women, in whom daytime glucose was followed by changes in several sleep families the next night. The menstrual cycle is a plausible explanation: glucose is highest in the luteal phase^49^, when nocturnal heart rate and skin temperature also rise^50^, so cycle phase could act as a time-varying common cause that we did not record. Differences between the sexes in the number of significant associations should be interpreted cautiously, because they also reflect differences in statistical power; tested directly, almost no association differed between men and women.

The clearest sleep-to-glucose signal involved sleep timing: after nights on which participants woke later or stayed in bed longer than usual, glucose was higher the next day, as in adolescents, in whom the effect was confined to the early part of the day^47^. Because glucose regulation follows a circadian rhythm, with a morning rise that varies between people^15,17,18^, a later wake time may shift the day relative to this rhythm rather than reflect a metabolic effect of sleep itself. The next-day effects were small, about 0.25 mg/dL over the day after waking; whether they accumulate over weeks, or are larger in people with diabetes, in whom glucose varies more, remains to be tested.

Nocturnal heart rate was the most consistent correlate of glucose, and its association was stronger within than between persons. A night with a heart rate 1 bpm above the participant’s own average was accompanied by glucose 0.56 mg/dL higher, nearly identical to the 5.7 mg/dL per 10 bpm reported in 105,196 nights of smart-ring and CGM data^51^. Several observations suggest that heart rate marks, rather than causes, a night with higher glucose. Within the night, changes in glucose preceded changes in heart rate by 25–30 min; the difference between higher- and lower-heart-rate nights was largest in the first 30 min of sleep and had largely disappeared by waking; and a higher heart rate than usual was followed by slightly lower, not higher, glucose the next day. The association was only slightly weakened by adjustment for the last meal and evening alcohol. Within the night, the relation reversed: in REM sleep, heart rate was higher and glucose lower than the night’s mean. Heart rate therefore seems to reflect different processes on the two timescales: across nights, influences that raise both heart rate and glucose, such as evening food intake^52^; within the night, the sympathetic activation that accompanies REM sleep^19^.

At both levels, heart rate and heart-rate variability accounted for most substantial associations (63% between and 75% within persons), compared to sleep architecture, continuity, and timing and duration. Faster breathing and lower high-frequency pulse rate variability were associated with higher and more variable glucose within persons only, and would have been missed by a cross-sectional comparison. High-frequency power is a commonly used index of cardiac vagal activity^45^, but it also decreases with faster breathing^53^, and pulse rate variability approximates heart-rate variability best at rest^54^; these two within-person findings may therefore partly reflect the same change in breathing. Taken together, the results indicate that, in adults without diabetes, the cardiorespiratory state during sleep is more closely related to glucose than the structure of sleep, and that a person’s deviations from their own baseline are more informative than differences between people.

Sleep apnoea was only weakly coupled to glucose in this cohort. Its severity was not associated with higher glucose between persons once BMI was accounted for, the pAHI did not predict next-day glucose, and daytime glucose did not predict the severity of sleep apnoea the following night. The single glucose-to-sleep association we found, more time above 140 mg/dL followed by fewer respiratory events, was one of 38,194 tests and runs counter to the clinical evidence, in which type 2 diabetes is associated with a higher incidence of obstructive sleep apnoea^5,55^. These results contrast with clinical cohorts, in which sleep apnoea is associated with abnormal glucose metabolism and incident type 2 diabetes^5^, and with the improvement in glucose tolerance with CPAP in prediabetes^12^. They suggest that the coupling of sleep apnoea and glucose emerges with adiposity, insulin resistance or longer exposure, and is small in metabolically healthy adults. Here, most participants had no more than mild sleep apnoea and glucose was in the normal range, which limits the power to detect an association; and nights with more respiratory events than usual were followed by slightly higher and more variable next-day glucose, so the signal may be small rather than absent. Within the night, glucose was lower, not higher, during respiratory events. Because respiratory events concentrate in REM sleep, this may reflect the REM-related fall in glucose; a polysomnography study found that sleep-disordered breathing in REM sleep reversed that fall^34^, a question that merits study with EEG-based staging.

Within the night, glucose fell to a nadir 4–5 h after sleep onset, as expected from the decline in brain and peripheral glucose use during sleep^13–15^, before the variable morning rise of the dawn phenomenon^15,17^. Superimposed on this course, glucose rose in deep sleep and fell in REM sleep, in line with polysomnography studies^20,21^ and with the association observed between coordinated slow oscillations and spindles and next-day glucose regulation^56^. The direction of these effects is consistent with known physiology. Cerebral glucose use falls in slow-wave sleep and returns to waking levels in REM sleep^16^, and reduced brain glucose use contributes to the fall in systemic glucose utilisation during sleep^14^, so a shift into REM sleep would increase glucose uptake by the brain. Growth hormone, secreted mainly in slow-wave sleep, may also contribute to the rise in deep sleep^13,15^. Sympathetic activity rises in REM sleep^19^ and would be expected to increase hepatic glucose output; that glucose was lower in REM sleep despite a higher heart rate suggests that, over the minutes of a REM bout, demand outweighs any sympathetic effect on supply. Much of the unadjusted REM deficit reflected the concentration of REM sleep late in the night: after adjustment for time since sleep onset, REM glucose remained below the night’s mean, but by only 0.23 mg/dL, and sleep stages and cardiorespiratory measures together explained less than 1% of glucose change over the next 15 min. These results imply that small overnight oscillations may therefore reflect normal sleep architecture rather than dysregulation. However, the effects of sleeping stages on glucose levels were small and because HSAT stages are derived from autonomic and movement signals, stage and heart-rate effects cannot be fully separated.

In a subcohort, a consumer smartwatch worn alongside CGM gave same-night associations that were consistent in direction with those of the HSAT, although fewer reached significance, and reproduced the alternation of glucose with deep and REM sleep and the REM heart-rate–glucose contrast. The cross-lagged associations could not be confirmed, but with 66 participants the watch had little power to detect them, and none of its cross-lagged estimates differed from those of the HSAT. With consumer devices authorised to flag signs of sleep apnoea^37^ and CGMs available without prescription^38^, combined sleep and glucose monitoring is becoming feasible outside the clinic; our results indicate that sleeping heart rate and breathing rate, relative to a person’s own baseline, are the most informative signals to combine.

Our study has several limitations. It is observational: within-person comparisons remove stable confounders and the cross-lagged models establish temporal order, but neither excludes time-varying confounders such as stress, illness or unlogged food. Sleep stages were derived from peripheral arterial tone, oximetry and actigraphy rather than EEG; this approach agrees moderately with polysomnography^57^, and misclassification would attenuate stage-specific estimates. The CGM recorded every 15 min and there is a time lag between the interstitial glucose and blood glucose, so effects on a timescale of minutes are blurred. Compression of the sensor during sleep can produce falsely low readings, which could contribute to low readings during the immobility of REM sleep. Most participants had three monitored nights, which limits within-person precision. Finally, the cohort comprised adults aged 40–70 years without diabetes in Israel, and the findings may not generalise to other ages, other populations or people with diabetes.

In conclusion, in adults without diabetes, sleep and glucose are linked across nights, from one night to the next day, and within the night. Sleep precedes, rather than follows, day-to-day changes in glucose; a sleeping heart rate or breathing rate above a person’s usual level marks nights with higher glucose; and overnight glucose follows the sleep cycle. These effects are small in people with normal glucose tolerance. Whether they are larger in people with prediabetes or diabetes, in whom glucose varies more, and whether improving sleep timing or treating sleep-disordered breathing improves glycaemia, should be tested in future studies.

## Methods

### Description of cohort

The data presented in this paper were collected between January 2020 and April 2025 from adult participants enrolled in the Human Phenotype Project (HPP), who underwent home sleep apnoea testing (HSAT) while wearing a continuous glucose monitor (CGM) as part of the study. The study was approved by the Institutional Review Board (IRB) of the Weizmann Institute of Science (Reference number: 1719-1), and all participants gave informed consent. The cohort is healthy at the time of recruitment (severe medical conditions and diseases were defined as exclusion criteria), and follow-up visits are scheduled every two years for 25 years. For full study design see Shilo et al.^39^.

Of 49,852 scored HSAT nights (11,657 participants) and 12,317 CGM sensor wearings (11,847 participants), 18,280 nights from 7,574 participants fell inside a CGM recording and remained after night exclusion. Applying the cohort criteria in order left 5,565 participants and 13,395 nights (Table 1). Participants were excluded if they were members of the young (18–35) or disease sub-cohorts of the HPP rather than the healthy main cohort, had a CGM sensor containing a reading below 40 or above 300 mg/dL, reported a diagnosis of type 2 diabetes, intermediate hyperglycaemia or hypoglycaemia without associated diabetes (ICD-11 5A11, 5A40, 5A41) on or before the CGM wear, reported a glucose-lowering medication (ATC A10, including GLP-1 receptor agonists and tirzepatide) on or before the wear, had a measured HbA1c of 5.7% or above, or were aged outside 40–70 years. This study cohort had a mean age of 51.1 ± 7.1 years and a mean body mass index (BMI) of 25.6 ± 3.9 kg/m^2^, 52.1% were women, and participants contributed a median of 3 nights (interquartile range (IQR) 2–3). Participant flow is shown in Extended Data Fig. 1.

GLP-1 receptor agonists (ATC A10BJ, and tirzepatide) were treated as glucose-lowering medications and excluded on the same basis as every other A10 agent, whether or not a further A10 drug was reported. A measured HbA1c was available for 53% of the eligible cohort, so for the remainder the absence of diabetes rests on reported diagnosis and medication alone.

### Sleep monitoring and feature derivation

Sleep was recorded by home sleep apnoea testing (HSAT) with the WatchPAT™ 300 device (ZOLL Itamar), as described^43,44^. The device records peripheral arterial tone, pulse oximetry and actigraphy, with body position, snoring and respiratory movement from a chest sensor; it does not record electroencephalography (EEG). Sleep stages (wake, light, deep and rapid eye movement (REM) sleep) are therefore HSAT-derived, an approach validated against polysomnography^57^. Overnight features of oxygen saturation, pulse rate, respiratory events, snoring, body position and sleep stages were extracted with the vendor software. The apnoea–hypopnoea index is the peripheral AHI (pAHI)^58^, and heart-rate variability derived from PAT is pulse rate variability (PRV); 352 PRV indices (time-domain, frequency-domain and nonlinear, over the whole night, non-REM, REM and wake) were computed with NeuroKit2^59^.

We derived 125 additional sleep features from the raw signals and the vendor event export, including the sleep-apnoea-specific hypoxic burden^60^, the heart-rate response to respiratory events^61^, the pulse-wave amplitude drop index^62^, cardiopulmonary coupling^63^, stage-transition probabilities^64^, timing regularity^65^ and a sleep-health score^66,67^. Breathing rate was estimated per 30-s epoch from the dominant spectral peak of the band-passed (0.1–0.5 Hz) respiratory-movement signal. Beat-to-beat intervals were rebuilt from the pulse-rate channel, intervals outside 0.3–2.0 s or more than 20% from the local median were rejected, and the root mean square of successive differences (RMSSD) was computed in 5-min windows. Counting vendor apnoea and hypopnoea markers in valid sleep reproduced the vendor pAHI (Spearman *ρ* = 0.999).

Sleep onset and offset were the first and last scored sleep epochs. Within-night analyses used a 1-min series in which a minute was asleep if at least half of its epochs were sleep.

### Night exclusion

To keep only continuous, completely recorded nights, we excluded nights on which the participant probably left the bed or ate during sleep, or that were incompletely recorded: a continuous wake bout of at least 30 min, or at least 5 upright minutes within one wake bout, inside the sleep period; a logged eating event of at least 25 kcal inside the sleep period; or a vendor valid analysis time below half of the total sleep time. Short awakenings in bed were kept. Glucose was not used, so nights were not selected on the outcome. Of the 19,827 CGM-linked nights, 1,547 (7.8%) were excluded (Extended Data Fig. 1). Of these, 846 (4.3%) were partially recorded, 507 (2.6%) had a long or upright wake bout and 263 (1.3%) had a logged eating event inside the sleep period; 66 nights met more than one criterion.

### Feature sets

For between-person analyses, each participant’s sleep features were averaged over their non-excluded nights (visit mean). We removed device and quality-control fields, features observed in fewer than 500 participants or constant in more than 95%, and exact duplicates. This left 557 sleep features, 539 of which are defined on a single night (Extended Data Fig. 2a).

### Continuous glucose monitoring

Interstitial glucose was measured with the FreeStyle Libre (Abbott) sensor, which records one reading every 15 min for up to 14 days (median 12.7 monitoring days per participant in the study cohort). Timestamps were read as UTC and converted to local time, and the clock was checked against an independent export of the same readings. Readings at the sensor floor (41.4 mg/dL) or ceiling (500.4 mg/dL) were treated as missing in all analyses, and the iglu metrics were recomputed without them using a Python implementation of iglu 3.3.0 that reproduces the package’s output. When glucose was related to sleep, CGM timestamps were shifted by −10 min to account for the lag between blood and interstitial glucose, and the first 24 h of each sensor (sensor warm-up) were discarded. When a participant had more than one sensor overlapping their nights, we used the sensor covering most nights.

For between-person analyses, we used 93 CGM features computed over the whole sensor recording: 41 metrics of the iglu battery^26,68^ and 52 additional features (glucodensity deciles^69^, detrended fluctuation analysis^70^, post-meal curve shape^71^ and dip^72^, glycation gap^73,74^ and dawn rise^75^; Extended Data Fig. 2b). For within-person analyses, the subset of these features that is defined on a single window (71 on day windows and 45 on night windows, which contain no meals) was recomputed on each window with the same formulas. Three windows were defined around each night *t*: the night (sleep onset to sleep offset), the preceding day (previous waking, or 16 h before onset, to onset; day *t*) and the following day (offset to the next onset, at most 16 h; day *t* + 1). A window was used if at least 70% of its expected 15-min readings were present; day windows shorter than 6 h were discarded.

### Redundancy clustering of features

To summarise the large matrices, we grouped features on each axis into redundancy clusters (Extended Data Fig. 2). The distance between two features was 1 − |Spearman *ρ*|, computed across participants with complete covariates, and we applied Ward hierarchical clustering^76^ with 50 sleep and 16 CGM clusters. The dendrogram leaf order fixed the row and column order of all figures. Clusters were labelled and grouped into 10 sleep and 5 CGM families by hand. Clustering was used for display and summary only; no test statistic depends on it. Because a cluster can hold features that run in opposite directions, such as heart rate and the NN interval, each feature was oriented before groups of feature pairs were summarised. Each cluster was given a reference feature whose higher values mean more of what the family name (sleep) or cluster name (CGM) states, for example mean heart rate during sleep, median glucose, time in range 63–140 mg/dL or sleep efficiency. A feature’s *ρ* was reversed in the summaries when its between-person Spearman correlation with the reference was −0.1 or lower; clusters with no direction in their name kept the direction of their medoid feature. Orientation changes only the sign used in the summaries, not any P value; 133 of 557 sleep and 17 of 93 CGM features were reversed.

### Between-person associations

For Fig. 2a, each of 4,786 participants with complete age, sex and BMI contributed their visit-mean sleep features and the CGM features of their linked sensor. Age was taken at the sleep study, and BMI from the anthropometric measurement nearest to it. For every sleep–CGM feature pair, we computed the Spearman partial correlation coefficient adjusted for age, sex and BMI, with listwise deletion per pair, and a two-sided P value from a *t*-test with *n* − 5 degrees of freedom. Pairs with fewer than 200 participants were not tested. The implementation matched pingouin^77^ on 300 random pairs. We applied Benjamini–Hochberg false discovery rate (FDR) correction^78^ at 5%, once over the full feature-level matrix (51,801 pairs). Fig. 2a,b shows only features that can be measured on a single night (538 sleep features in 48 clusters and 45 CGM features in 6 clusters; 24,210 pairs), so that panels a and b share rows and columns. Each cell summarises one group of related features (all pairs between one sleep family and one CGM cluster): its area shows −log_10_ q of the group’s strongest pair, its colour the median *ρ* of the group’s significant pairs, and its number the count of significant pairs.

### Sex

For Extended Data Figs. 3 and 4, the between-person, same-night within-person and cross-lagged analyses were repeated in men and in women (between persons, 2,287 men and 2,499 women). Sex was dropped from the covariates (leaving age and BMI), and FDR correction was applied within each sex’s matrix. Stratified estimates alone do not test for a difference, so each pair’s two sex-specific partial correlations were compared with a two-sided Fisher z test, with Benjamini–Hochberg correction within the matrix. The degrees of freedom were n − 2 − p for the between-person correlations and N − k − p − 1 for the within-person correlations of Fig. 2b, where N is nights, k participants and p = 2 covariates. Night-to-night variation was compared between the sexes as the ratio, women to men, of the pooled within-person s.d. of each nightly feature (deviations from the participant’s own mean, in participants with at least two nights).

### Sex differences in cohort characteristics

For Supplementary Fig. 1, men and women were compared on the participant-level values of Table 1 with a two-sided Mann–Whitney U test (effect size the rank-biserial correlation, positive when values are higher in women). P values were Benjamini–Hochberg corrected across the 14 characteristics shown.

### Within-person associations on the same night

For Fig. 2b, the unit was a CGM-linked night, and each sleep feature of night *t* was related to the CGM features of the same night window. We used a within-person partial Spearman correlation, the rank form of the repeated-measures correlation^79^. For each pair, nights with a missing value were dropped and participants with at least two remaining nights were kept. Both features were ranked, and the ranks and covariates were centred on each participant’s own mean. Centring removes every characteristic that is stable within a person, such as age, sex and BMI. We then partialled out night-varying covariates, and *ρ* was the correlation of the residuals, with a *t*-test on *N* − *k* − *p* − 1 degrees of freedom (*N* nights, *k* participants, *p* covariates). Pairs required at least 200 nights and 100 participants.

Base covariates were day of the week, CGM sensor day and HSAT night index (first-night effect). The Fig. 2b model also adjusted for the last meal before sleep (time to onset, energy and carbohydrate), the same CGM feature on the preceding day, and evening alcohol (grams logged in the 6 h before onset), with continuous covariates ranked and centred like the features. The median pair included 8,330 nights from 3,311 participants. Each adjusted model was compared with the base model on the same nights, and in participants with wearable step data we further adjusted for steps in the 4 h before sleep onset (median 1,988 nights from 806 participants per pair; Supplementary Fig. 3a,b).

### Cross-lagged within-person models

For Fig. 3b, we estimated two cross-lagged paths along the sequence night *t* − 1 → day *t* → night *t* → day *t* + 1. For glucose to sleep, each sleep feature on night *t* was modelled on a CGM feature on day *t*, adjusted for the same sleep feature on night *t* − 1, the participant’s preceding non-excluded HSAT night starting 12–36 h earlier (available for 3,438 nights from 2,542 participants). For sleep to glucose, each CGM feature on day *t* + 1 was modelled on a sleep feature on night *t*, adjusted for the same CGM feature on day *t*. Both directions were adjusted for age, sex, BMI, day of the week, CGM sensor day and HSAT night index.

The primary model was a hybrid within–between (Mundlak) specification^80,81^, which also adjusts for each participant’s mean of the predictor and of the lagged outcome, so the cross-lagged coefficient reflects deviations from the participant’s own mean and avoids the trait confounding of the classic cross-lagged panel model^32^. The statistic was a rank partial correlation from Frisch–Waugh–Lovell residuals^82^, with participant-clustered (CR1) standard errors^83^ and *P* values from a *t* distribution on *G* − 1 degrees of freedom (*G* participants). FDR correction was applied over each full matrix (38,194 glucose-to-sleep and 38,263 sleep-to-glucose pairs; median 2,604 nights from 1,975 participants and 9,217 nights from 4,411 participants per pair, respectively). To test whether the asymmetry reflected sample size, we refitted the sleep-to-glucose model on the glucose-to-sleep nights only (median 2,381 nights from 1,832 participants). Links in Fig. 3b are groups of feature pairs between a CGM cluster and a sleep feature family with at least one significant pair, coloured and sized as in Fig. 2a,b.

### Matched nights

Fewer nights qualify for glucose to sleep, which needs a preceding HSAT night, than for sleep to glucose. To check that this difference in sample size does not explain the asymmetry of Fig. 3b, the sleep-to-glucose model was refitted on only the nights that also qualify for glucose to sleep, and each pair’s *ρ* was compared with its all-night estimate (Supplementary Fig. 3c; 37,122 pairs estimable in both samples).

### Food before sleep

Food eaten in the evening can affect both that night’s sleep and the next day’s glucose. As a sensitivity analysis, the hybrid cross-lagged models of Fig. 3b were refitted with two more covariates: the total energy (kcal) and carbohydrate (g) of all eating events logged in the 4 h before sleep onset on night t, set to 0 when nothing was logged in that window. Nights with no eating event logged in the 10 h before sleep onset were excluded, because the meal report of those nights was considered unreliable (10,988 of 13,395 nights from 4,774 participants remained). The same models without the food covariates were also fitted on the same nights, so the effect of the adjustment could be separated from that of the smaller sample (Supplementary Fig. 3d).

### Glucose curves by within-person tercile

For Fig. 2c–e and Supplementary Figs. 2 and 4, CGM readings (lag-shifted, warm-up removed) were interpolated onto a 15-min grid anchored at sleep onset (0 to +10 h; from −2 h in Fig. 2c–e) or at waking (−10 to +14 h); grid points within a reading gap of more than 45 min were set to missing. We used nights whose analysis window met the coverage rules, from participants with at least two such nights (Supplementary Fig. 2: 10,632–11,142 nights from 4,144–4,317 participants; Supplementary Fig. 4: 10,571–10,659 nights from 4,118–4,149 participants). The features were heart rate during sleep, ln high-frequency PRV power and breathing rate (Supplementary Fig. 2), and wake time, time in bed and pAHI (Supplementary Fig. 4).

Each feature was centred on the participant’s mean, and nights in the top and bottom thirds of the pooled deviations were labelled higher and lower than usual. Each night’s curve was centred on the participant’s mean curve, and we plotted the participants’ average curve plus each group’s mean deviation, with 95% confidence intervals (CIs) from 1,000 participant bootstrap resamples^84^. In Supplementary Figs. 2b and 4b, expectile curves (0.03, 0.1, 0.5, 0.9, 0.97) of the window median glucose deviation on the feature deviation were fitted by asymmetric least squares^85^ on a cubic B-spline basis^86^, and the slope by Huber robust regression^87^. In Supplementary Figs. 2c and 4c, the published statistic was refitted as nested linear models on the nights with every covariate (8,131– 8,482 nights from 3,238–3,364 participants; 9,355–9,434 nights from 4,435–4,467 participants), adding covariates in the order of the Fig. 2b or Fig. 3b model; the final step reproduced the published *ρ*.

### Glucose across sleep cycles and bouts

#### Whole-night glucose

For the whole-night glucose curve (not shown), we used 12,947 nights from 5,479 participants that lay fully inside a CGM recording with at least 80% of the expected readings during the sleep period. Each night’s sleep period, from sleep onset (after sleep latency) to sleep offset, was divided into steps of 5%, extended by 25% of its length before onset and after offset (31 nodes). Each CGM reading was assigned to the nearest node within half a step, and readings at the same node were averaged. Each participant’s nights were averaged into one curve, so that every participant counted once, and the cohort curve was the mean of participant curves at each node, with 95% CIs from 1,000 participant bootstrap resamples^84^.

#### Illustrative night

The night in Fig. 4a was chosen from the in-sleep 15-min grid of Supplementary Fig. 5a–e (11,869 nights). We kept nights whose sleep period was within 30 min of the cohort median (391 min), with a glucose value in every 15-min slot, at least four deep-dominant and four REM-dominant slots, a pAHI of 0.5–4 events/h, less than 4% of in-sleep slots awake and no slot more than 8 points from the night’s trend (95 nights). These were ranked by the difference between the night’s correlation of residual glucose with the deep-sleep fraction and its correlation with the REM fraction, and one of the four highest-ranked nights was chosen by eye. Heart rate and SpO_2_ are 1-min means of valid 1-Hz HSAT samples (SpO_2_ smoothed with a centred 3-min mean), respiratory events are vendor-scored apnoeas and hypopnoeas, body position is the 1-min mode of the HSAT position channel, and CGM readings are shifted by the 10-min sensor lag.

#### Lagged cross-correlation

For Fig. 4b, we used the in-sleep 15-min grid of Supplementary Fig. 5a–e, with glucose shifted by the sensor lag. Each sleep signal summarised the 15 min ending at the reading: the fractions of REM, deep sleep and wake, mean heart rate and SpO_2_, breathing rate, and apnoea–hypopnoea markers in the preceding 20 min. Nights needed at least 12 consecutive in-sleep slots (3 h). Within each night, glucose and each signal were detrended with a cubic polynomial in time since onset, and the normalised cross-correlation r(k) = corr(x(t), g(t + k)) was computed for k = −120 to +120 min in 5-min steps, requiring at least 8 overlapping pairs. Because CGM readings are 15 min apart, the sleep-signal window for each reading and lag was rebuilt from the 1-min HSAT series: the 15 min (20 min for respiratory events) ending k minutes before the reading, with at least 8 min of data, ending within the night’s in-sleep span. At the 15-min lags, this reproduced the readings-only cross-correlation within 0.013 for every signal except wake (0.030). Night values were Fisher z-transformed, averaged within participant and then across participants, with 95% CIs from 1,000 participant-bootstrap resamples. The null distribution came from 100 draws in which each sleep series was circularly shifted within its night by at least 1 h.

#### Analysis grid

For Supplementary Fig. 5a–e, each in-sleep CGM reading (lag-shifted) was paired with the fractions of the preceding 15 min spent in each HSAT-derived stage and with the 15-min mean heart rate and SpO_2_. Nights had to lie fully inside a CGM recording with at least 80% of expected readings and at least 2 h of sleep. Glucose was expressed as a percentage of the pre-sleep baseline (mean of readings 60 to 15 min before onset) and regressed on a night fixed effect and a 4-degree-of-freedom natural spline of time since onset, fitted on all in-sleep readings; the residual, in percentage points (pp) of baseline, was the analysis scale. The median baseline was 99.0 mg/dL, so 1 pp corresponds to about 1 mg/dL. The grid contained 312,201 readings from 11,869 nights and 5,270 participants. A 15-min slot was labelled REM if its REM fraction was at least 0.5. For cycle and deep-sleep analyses, each slot took the stage with a fraction of at least 0.5 (light, deep, REM or wake), or was labelled mixed otherwise.

#### Sleep cycles

A cycle was a maximal run of light-sleep slots followed immediately by a deep-sleep run and then a REM run on consecutive slots of one night. Glucose was expressed relative to the reading at light-sleep onset (100 at time zero), after removing the overnight trend: 100 + 100 × (*d*(*t*) − *d*(0)) / *g*(0), where *d* is the residual in mg/dL and *g* is glucose. We analysed all cycles on real time from light-sleep onset (6,757 cycles, 5,217 nights, 3,499 participants; time points kept while at least 25% of cycles were running; not shown) and a pure-phase subset with each phase lasting at least 30 min and the first 30 min of each phase aligned to its own onset (806 cycles, 780 nights, 719 participants; Supplementary Fig. 5e). Curves were averaged within and then across participants, with 95% CIs from 1,000 participant bootstrap resamples.

#### REM, deep-sleep and respiratory-event bouts

A REM bout was a maximal run of consecutive REM slots within a night, and a deep-sleep bout a maximal run of consecutive deep-sleep slots (the 273 slots with equal REM and deep fractions of 0.5 were assigned to REM, as in the REM label). Because single apnoeas and hypopnoeas (median 15 s) are far shorter than the CGM interval, we defined respiratory-event bouts on the REM-bout timescale: minutes with at least one apnoea or hypopnoea in the surrounding 5-min window were joined across gaps of up to 5 min, runs of at least 10 min were kept, and a slot belonged to a bout if at least half of it did. The analysis used 41,160 REM bouts, 32,667 deep-sleep bouts and 35,519 respiratory-event bouts, stratified by length (15, 30, 45 and ≥60 min; Supplementary Fig. 5a–d). For each bout, we took the residual glucose at 15-min lags from 60 min before bout start to 60 min after its end, within the sleep period. Bouts of 60 min or longer were aligned separately to their start and end. Curves were summarised as for cycles.

#### Permutation null

Start-aligned REM and respiratory-event curves were compared with 500 permutations in which bout starts were redrawn within each night, preserving bout lengths, the night’s observed range and at least one empty slot between bouts. The null thus accounts for bout length and sleep-period membership, and the residual scale for time of night. The two-sided empirical *P* value was (1 + number of permutations at least as far from the null median as the observation) / 501 (minimum 0.002). Because the null was not centred on zero, a lag was considered to depart from the null only if it lay outside the 95% null band and exceeded the null median in absolute value. No null was computed for deep-sleep bouts.

### Attribution of short-horizon glucose change

For Fig. 4d and Supplementary Fig. 5f, we asked which features of the preceding 30 min of sleep predict the change in glucose over the next 15 or 30 min. Each row was one in-sleep slot *t*, and the outcome was the change in residual glucose, *r*(*t* + *h*) − *r*(*t*), with *h* = 15 or 30 min on the lag-corrected clock. Predictors were computed from the 1-min sleep series over the 30-min window ending at *t* and were grouped into predictor groups:

- REM sleep: REM fraction of the window, whether slot *t* is a REM slot, and time elapsed in the current REM run.
- Deep sleep: the same three variables for deep sleep.
- Respiratory events: apnoea–hypopnoea rate, duty cycle (event time divided by window time), hypoxic burden^60^ (area between the pre-event SpO_2_ baseline and the 1-Hz SpO_2_ curve, in %·min), minimum SpO_2_, and whether slot *t* lies in a respiratory-event bout.
- Heart rate: mean heart rate, its deviation from the night mean, and its slope within the window.
- PRV: mean 5-min RMSSD and its deviation from the night mean.
- Falsification group: the number of body-position changes, which has no known direct path to glucose.

Event timing for duty cycle and hypoxic burden was available for 61.7% of events; windows without events were set to zero and windows whose events all lacked timing to missing. The complete-case samples comprised 227,445 slots (30-min horizon) and 237,052 slots (15-min horizon) from 5,241 participants.

The night fixed effect was absorbed by within-night demeaning, wake fraction and a 4-degree-of-freedom spline of time since onset were partialled out^82^, and variables were standardised. The two deviation-from-night-mean variables became identical to the window means after demeaning and were dropped (15 predictors retained). We decomposed the partial *R*^2^ into group contributions with the exact Shapley value, the Lindeman–Merenda–Gold decomposition^46,88^: each group’s contribution is averaged over all orders of entry, the value of a subset is the *R*^2^ of a separate least-squares fit, and contributions sum to the full-model partial *R*^2^ (0.00520 at 30 min and 0.00464 at 15 min). Fig. 4d and Supplementary Fig. 5f show each group’s share of this total, with 95% CIs from 1,000 participant bootstrap resamples. Because Shapley values share variance among correlated predictors, the falsification group was judged on its entered-last *R*^2^ (prespecified threshold 0.005). The model without deep sleep (Fig. 4d and Supplementary Fig. 5f, grey dashes) was fitted on the same rows; its partial *R*^2^ was 0.00378 at 30 min and 0.00336 at 15 min. Standardised coefficients were estimated with participant-clustered standard errors and Benjamini–Hochberg correction over predictors (maximum variance inflation factor 5.22). Sensitivity analyses used a 15-min predictor window and an analysis-of-covariance specification with the current residual as a covariate.

### Replication with a consumer smartwatch

#### Galaxy Watch subcohort

To test whether the main findings replicate with a consumer wearable, we analysed HPP participants who wore a Samsung Galaxy Watch 7 while wearing a CGM. Of 115 participants whose watch sleep overlapped a CGM connection, the criteria of the main cohort, applied in the same order, left 66 (Extended Data Fig. 1; Supplementary Table 1). Medication use was assessed during the connection, HbA1c was the measured value nearest to the connection’s end, and age was taken at each sleep episode. Each night was the longest eligible main sleep episode in a local noon-to-noon day, giving 555 nights linked to CGM. From the smartwatch’s sleep stages^89,90^ and its 5-min pulse, heart-rate variability (RMSSD, SDNN)^91^, SpO_2_^92,93^, breathing rate^94^ and wrist temperature, we derived nightly analogues of 90 features of the HSAT (WatchPAT™) atlas and 18 visit-level descriptors. The remaining 449 features need signals the watch does not record, such as the PAT waveform, scored respiratory events, body position or a beat-to-beat sequence. CGM processing followed the main analysis: a 10-min sensor lag, removal of the first 24 h of each sensor, the same CGM feature battery, and at least 70% of expected readings in each window.

#### Galaxy Watch analyses

Each analysis of Fig. 5 reused the code of the HSAT figure it replicates. Fig. 5a used the Fig. 2b model on participants with at least two complete nights, and Fig. 5b the hybrid model of Fig. 3b, adjusted for age, sex and BMI. A pair was tested when it had at least 80 nights and 20 participants (200 and 100 in Figs. 2 and 3), and at least 20 participants in whom both features varied, because sparse features such as rare stage transitions can otherwise reach significance on very few participants. Only the 16 of 90 watch sleep features whose within-person agreement with the HSAT was *ρ* ≥ 0.5 were tested (Device agreement, below), with Benjamini–Hochberg correction within each model; because this threshold was set after the associations had been examined, the restriction is exploratory, and results at thresholds from 0 to 0.9 are reported as a sensitivity analysis. Each row of Fig. 5a,b shows the strongest pair (smallest q) of a sleep-cluster (Fig. 5a) or sleep-family (Fig. 5b) × CGM-cluster combination that was significant on either device. Galaxy Watch 95% CIs are percentile intervals from 1,000 participant-bootstrap resamples that refit the ranks and adjustments. HSAT 95% CIs use the Fisher z standard error |z|/Φ^−1^(1 − P/2) implied by each pair’s two-sided P value, and the device difference was tested by a z test on the two Fisher z values with this standard error, Benjamini–Hochberg-adjusted over the rows of each panel. For within-night analyses, lag-shifted CGM readings and watch stages were placed on a 15-min grid, a slot needing at least 8 staged minutes (12,749 readings from 490 nights). The night in Supplementary Fig. 7 was chosen, as for Fig. 4a, from nights whose sleep period was within 30 min of the subcohort median (402 min), with wake in less than 5% of in-sleep 15-min windows, at least two deep-sleep and two REM bouts of 15 min or longer, no gap over 15 min in the stage or glucose records and no reading more than 8 points from the night’s cubic trend (9 nights). These were ranked by the difference between the night’s correlation of detrended glucose with the deep-sleep fraction and its correlation with the REM fraction; the night shown is the highest-ranked one with every watch signal recorded (third overall). Pulse, SpO_2_ and breathing rate are the watch’s saved 5-min means; wrist temperature is shown at its saved timestamps within 20–42 °C. The lagged cross-correlation (Fig. 5c) followed Fig. 4b: for each reading and each lag k from −120 to +120 min in 5-min steps, the deep, REM and wake fractions of the 15 min ending k minutes before the reading were integrated exactly from the watch’s native stage intervals (at least 8 min of data, ending within the night’s in-sleep span); glucose and each fraction were detrended within the night with a cubic polynomial in time since onset, the night’s Pearson correlation required at least 8 pairs, and night values were Fisher z-transformed and averaged within and then across participants, with 95% CIs from 1,000 participant-bootstrap resamples. The null distribution came from 100 draws in which each night’s stage series was circularly shifted by at least 1 h. On the watch, the deep-sleep correlation peaked at +5 min (r = 0.105) and the REM correlation at +10 min (r = −0.083); as on the HSAT, these lag profiles are descriptive and do not establish a delay or direction. Whole-night curves, sleep cycles and REM and deep-sleep bouts were also computed on the watch with the definitions of the whole-night glucose curve and of Supplementary Fig. 5a–e (not shown). The heart-rate and glucose contrast (Fig. 5d) repeated Fig. 4c on the watch’s 15-min in-sleep grid. A slot took the stage covering at least half of it, light and deep sleep formed NREM, and pulse and lag-shifted glucose were expressed as deviations from the night’s mean (9,637 slots with both signals). Each participant’s REM and NREM means were compared in the 60 participants with both stages, and again after removing a natural cubic spline (4 df) of time since sleep onset fitted across nights. Across nights, mean sleeping pulse and mean in-sleep glucose were centred on the participant’s own mean, nights were split into equal halves by the rank of the pulse deviation, and each participant’s mean was taken in each half (360 nights from 56 participants). On both devices, each contrast is the median over participants of the paired difference, with a 95% CI from 1,000 participant-bootstrap resamples and a paired Wilcoxon signed-rank test; the HSAT halves use the night’s median glucose, as in Fig. 4c. Fig. 5d draws the participants’ paired differences as box plots. The P values drawn in Fig. 5c,d test for a difference between devices. In Fig. 5c, at each lag, z = (r_watch − r_HSAT)/√(SE_watch^2^ + SE_HSAT^2^), with each standard error taken as the width of its 95% bootstrap CI divided by 2 × 1.96. In Fig. 5d, the watch participants’ paired differences were compared with the HSAT participants’ by a two-sided Mann–Whitney U test. Both were Benjamini–Hochberg-adjusted within the panel, over the 98 lags of deep and REM sleep in Fig. 5c and over the six contrasts in Fig. 5d. As in Fig. 5a,b, the two samples were treated as independent. Galaxy Watch sleep–wake and sleep-stage estimation has been validated against polysomnography^89^.

#### Device agreement

For Supplementary Fig. 6, a smartwatch (Galaxy Watch 7) night and an HSAT (WatchPAT™) night were matched when the recordings overlapped by at least 3 h and by at least half of each device’s recording, and nights matching more than one recording were removed (73 nights from 35 participants). Each participant’s features were averaged over their matched nights, and every smartwatch feature was correlated with every HSAT feature across participants by Spearman correlation. For each feature measured by both devices, the systematic difference was the mean over participants of their mean smartwatch − HSAT difference, with a 95% CI from 2,000 participant-bootstrap resamples. For the feature restriction of Fig. 5a,b, every smartwatch sleep feature was given an HSAT counterpart, from the HSAT feature table or, where none existed, computed from the HSAT hypnogram and signals with the code used for the smartwatch. Within-person agreement was the Spearman *ρ* of the matched-night values after removing each participant’s mean, in participants with at least two matched nights; 78 of the 90 features had a value, and the other 12 lacked a counterpart (8 vendor heart-rate-variability features) or were constant.

### Statistical analysis and software

All tests were two-sided. Multiple testing was controlled with the Benjamini–Hochberg FDR at 5%^78^, applied separately to each full feature-level matrix (one family per matrix) and, in the attribution model, over predictors. Confidence intervals for curves and Shapley shares were obtained by bootstrap resampling of participants (1,000 resamples, percentile method)^84^. For matrices, the median number of nights and participants per feature pair is reported. The analyses are observational, and no association should be read as causal.

Analyses were performed in Python 3.11 with NumPy 1.26.4^95^, pandas 2.2.3^96^, SciPy 1.17.1^97^, statsmodels 0.14.6^98^ (with patsy 1.0.2), scikit-learn 1.8.0^99^, pingouin 0.6.1^77^, PyArrow 23.0.1 and Matplotlib 3.10.8^100^.

## Author contributions

S.K. conceived the project, designed and conducted all analyses, interpreted the results and wrote the manuscript. H.R. conducted some analyses, reviewed the results and the manuscript. D.K. reviewed the results and manuscript. A.G. performed clinical data preprocessing. A.W. developed protocols and oversaw sample collection. E.S. and S.S. conceived and directed the project, designed the analyses, and reviewed the results and the manuscript.

## Competing interests

H.R. is an employee of Pheno.AI Ltd., a biomedical data science company in Tel-Aviv, Israel. A.W. and E.S. are advisors to Pheno.AI Ltd. Other authors declare no competing interests.

## Additional information

Correspondence to Eran Segal and Smadar Shilo.

## Data availability

Data in this paper are part of the Human Phenotype Project (HPP) and are accessible to researchers from universities and other research institutions at https://humanphenotypeproject.org/data-access. Interested bona fide researchers should contact to obtain instructions for accessing the data.

## Code availability

GitHub link – https://github.com/SarahKohn/sleep-glucose-dynamics

## Acknowledgments

We thank the members of the Segal group for fruitful discussions. S.K. is supported by the Ariane de Rothschild Women Doctoral Program. E.S. is supported by the Crown Human Genome Center; the Larson Charitable Foundation New Scientist Fund; the Else Kröner Fresenius Foundation; the White Rose International Foundation; the Ben B. and Joyce E. Eisenberg Foundation; the Nissenbaum Family; Marcos Pinheiro de Andrade and Vanessa Buchheim; Lady Michelle Michels; Aliza Moussaieff; and grants funded by the Minerva Foundation, with funding from the Federal German Ministry for Education and Research and by the European Research Council and the Israel Science Foundation. Funded by the European Union Project 101095540 IMMEDIATE. Views and opinions expressed are, however, those of the author(s) only and do not necessarily reflect those of the European Union. Neither the European Union nor the granting authority can be held responsible for them. The funders had no role in study design, data collection and analysis, decision to publish or preparation of the manuscript.

## Extended Data

**Extended Data Fig. 1.**
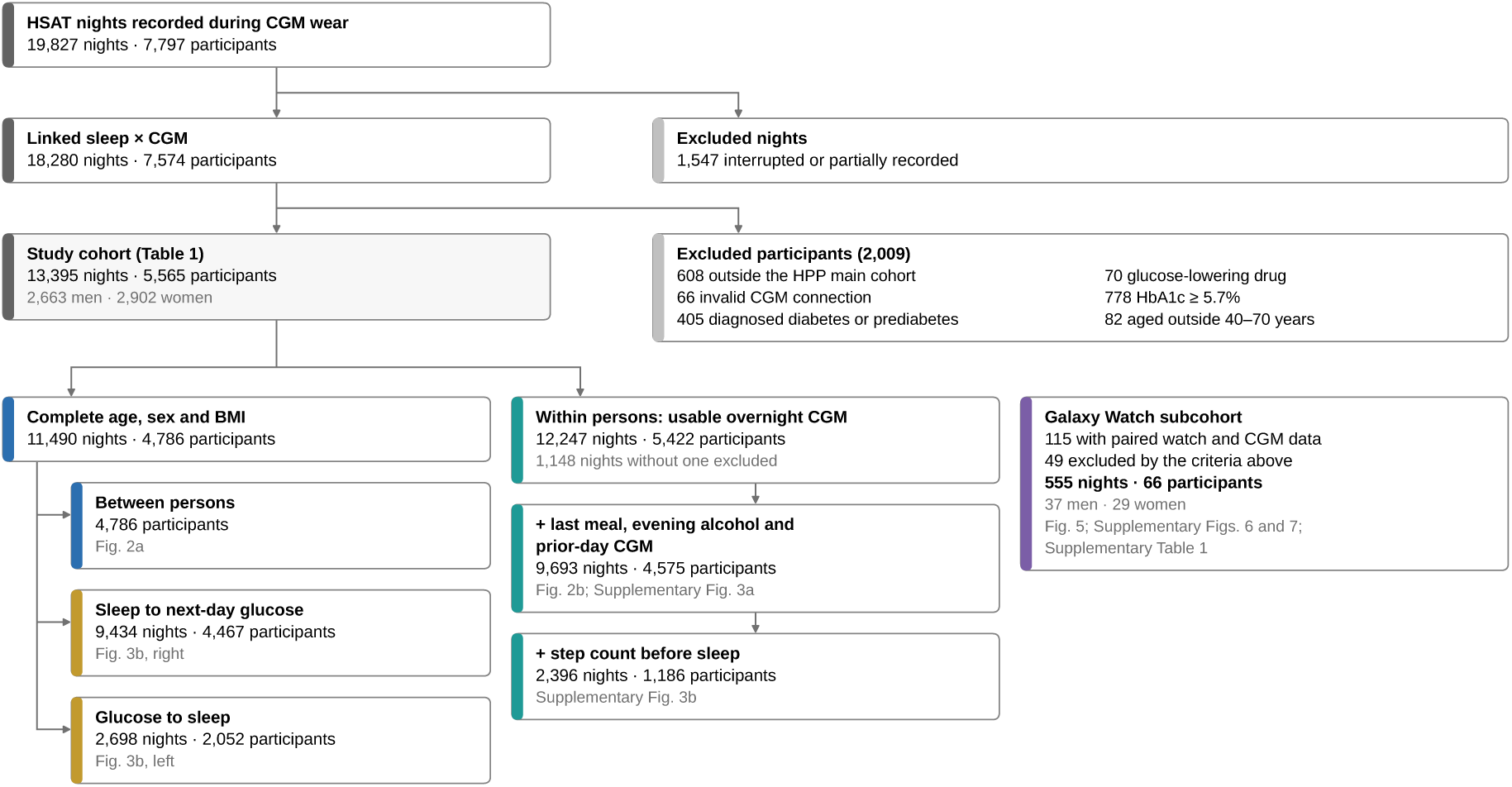
Participant flow. The diagram runs from HSAT recorded while participants wore a CGM sensor to the sample used in each analysis. Nights in which the participant probably got out of bed during sleep, logged a meal during sleep, or had less than half of the sleep time recorded with valid signal were excluded. Participants were then excluded, in the order shown, if they were outside the HPP main cohort (the young cohort or a disease cohort), had a CGM connection with any reading below 40 or above 300 mg/dL after removal of the device range limits, reported a diagnosis of type 2 diabetes, intermediate hyperglycaemia or hypoglycaemia without diabetes (ICD-11 5A11, 5A40, 5A41), took a glucose-lowering drug (ATC A10, including GLP-1 receptor agonists and tirzepatide), had a measured HbA1c of 5.7% or higher (a missing HbA1c did not exclude), or were outside 40–70 years of age at the sleep test. The box on the right gives the Galaxy Watch subcohort of the wearable replication (Fig. 5), restricted to the same criteria: of 115 watch wearers with a sleep episode during CGM wear, 20 were outside the HPP main cohort, 1 had an invalid CGM connection, 12 a reported diagnosis, 0 a glucose-lowering drug, 11 an HbA1c of 5.7% or higher and 5 were outside 40–70 years, leaving 66 participants (37 men, 29 women) with 555 sleep episodes. Between-person and cross-lagged analyses require complete age, sex and BMI. Same-night within-person analyses require usable overnight glucose; nights are excluded when they fall within the first 24 h of a sensor’s wear (sensor warm-up), when fewer than 70% of the expected 15-min readings are present, or when the recording is too short (under 2 h) to derive glucose features. The adjusted same-night model also requires a logged last meal and evening alcohol intake and usable glucose on the preceding day, and the physical-activity model additionally requires a wearable step count before sleep onset. Cross-lagged models require usable glucose on the day before (day t) and the day after (day t + 1) the night for sleep to glucose, and usable glucose on day t together with an HSAT night 12–36 h earlier for glucose to sleep. Each sleep–glucose feature pair can lose further nights to missing feature values, so the figures report the median sample size per pair. BMI, body mass index; CGM, continuous glucose monitoring; HbA1c, glycated haemoglobin; HPP, Human Phenotype Project.

**Extended Data Fig. 2.**
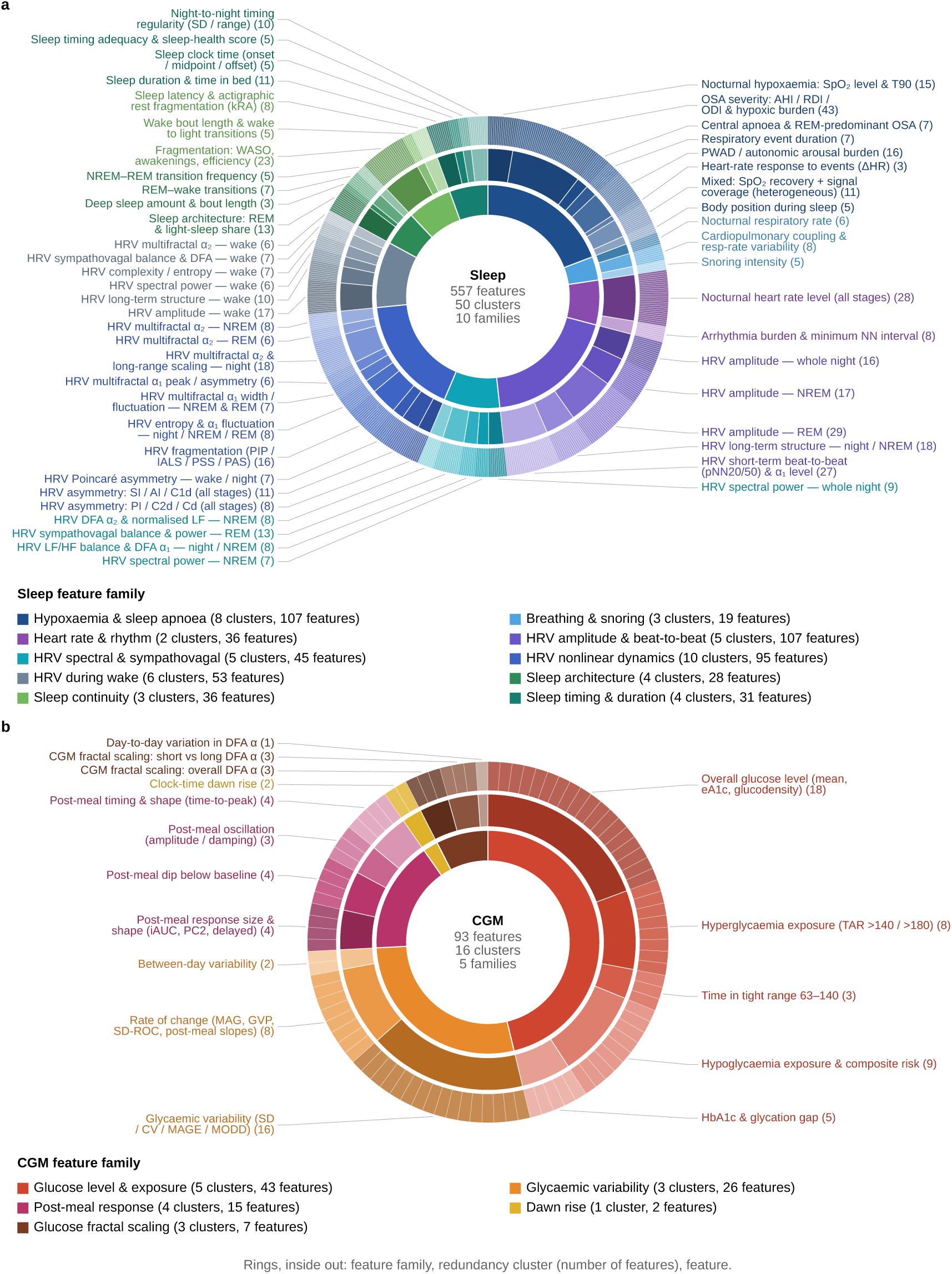
The sleep and glucose feature sets. **a**, The 557 sleep features and **b**, the 93 CGM features. In each ring chart, the outer ring has one slice per feature, the middle ring groups features into redundancy clusters (50 sleep, 16 CGM; number of features in brackets) and the inner ring groups clusters into families (10 sleep, 5 CGM). Features within a cluster follow the dendrogram order of the clustering. Colours match the glucose curves of Fig. 2c–e and the CGM boxes of Fig. 3b: each family has its own hue, cold for sleep and warm for CGM, and each cluster is a shade of its family’s hue. AHI, apnoea–hypopnoea index; C1d, C2d and Cd, contributions of heart-rate decelerations to short-term, long-term and total variability; CGM, continuous glucose monitoring; CV, coefficient of variation; DFA (*α*, *α*_1_, *α*_2_), detrended fluctuation analysis (scaling exponents, short- and long-term); eA1c, estimated HbA1c; GVP, glycaemic variability percentage; HbA1c, glycated haemoglobin; HF, high frequency; HRV, heart-rate variability; iAUC, incremental area under the curve; IALS, inverse average length of acceleration/deceleration segments; kRA, rest-to-activity transition rate; LF, low frequency; MAG, mean absolute glucose change; MAGE, mean amplitude of glycaemic excursions; MODD, mean of daily differences; NN, normal-to-normal interval; NREM, non-rapid eye movement; ODI, oxygen desaturation index; OSA, obstructive sleep apnoea; PAS, percentage of alternating segments; PC2, second principal component; PI, Porta’s index; PIP, percentage of inflection points; pNN20/50, percentage of successive intervals differing by more than 20/50 ms; PSS, percentage of short segments; PWAD, pulse wave amplitude drop; RDI, respiratory disturbance index; REM, rapid eye movement; SD, standard deviation; SD-ROC, standard deviation of the rate of change; SI and AI, slope and area indices of Poincaré-plot asymmetry; SpO_2_, peripheral oxygen saturation; T90, time with SpO_2_ below 90%; TAR, time above range; WASO, wake after sleep onset; ΔHR, heart-rate response.

**Extended Data Fig. 3.**
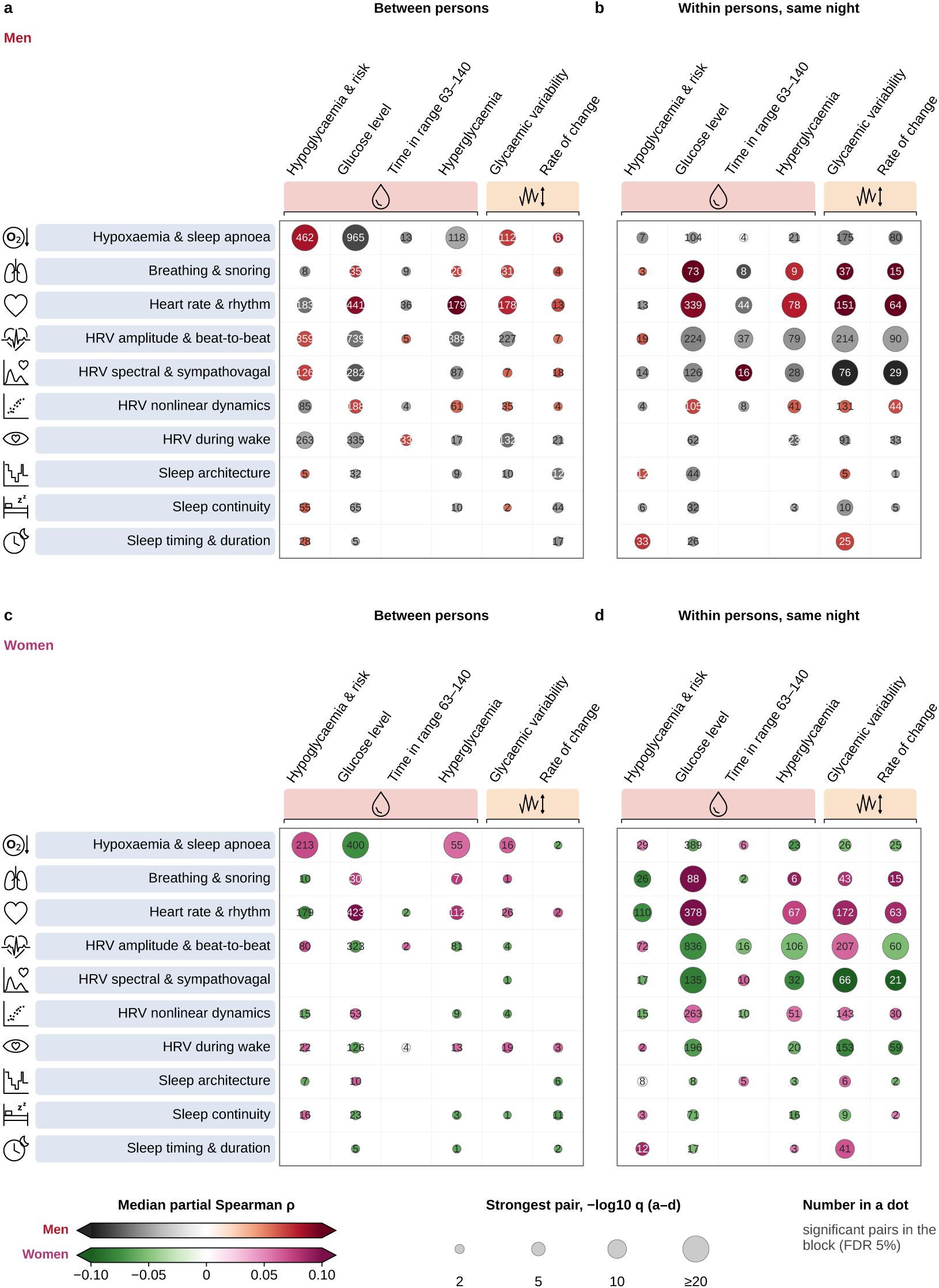
Sleep and glucose associations in men and women. The dot matrix of Fig. 2 drawn separately for men (**a**,**b**) and women (**c**,**d**), with sleep features by family (rows) and CGM features by cluster (columns). **a**,**c**, Between persons (2,287 men and 2,499 women with complete covariates), adjusted for age and BMI; 6,531 (27%) and 2,322 (10%) of 24,210 feature pairs are significant. **b**,**d**, Within persons on the same night, with the Fig. 2b adjustment and person-mean centring; median 3,995 nights from 1,581 men and 4,335 nights from 1,730 women per feature pair; 2,921 of 24,209 (12%) and 4,194 of 24,210 (17%) pairs are significant. Dot area shows −log_10_ q of the group’s strongest pair, the number inside is the count of significant pairs, and colour shows the median partial Spearman *ρ* of the significant pairs, with features oriented as in Fig. 2; an empty cell contains no significant pair. Men are drawn on a grey–red scale and women on a green–pink scale, both spanning ±0.10 like the navy–crimson scale of Fig. 2, so colours compare value for value. Significance is a 5% Benjamini–Hochberg false discovery rate within each sex’s matrix, and sex is dropped from the covariates. A difference in the number of significant pairs is not itself a test of a sex difference: pair by pair, 533 of 50,684 between-person pairs differ between the sexes at q < 0.05 by a two-sided Fisher z test (1.05%), and within persons no pair of 24,209 survives correction. BMI, body mass index; CGM, continuous glucose monitoring; HRV, heart-rate variability; time in range 63–140, time with glucose between 63 and 140 mg/dL; *ρ*, partial Spearman correlation coefficient.

**Extended Data Fig. 4.**
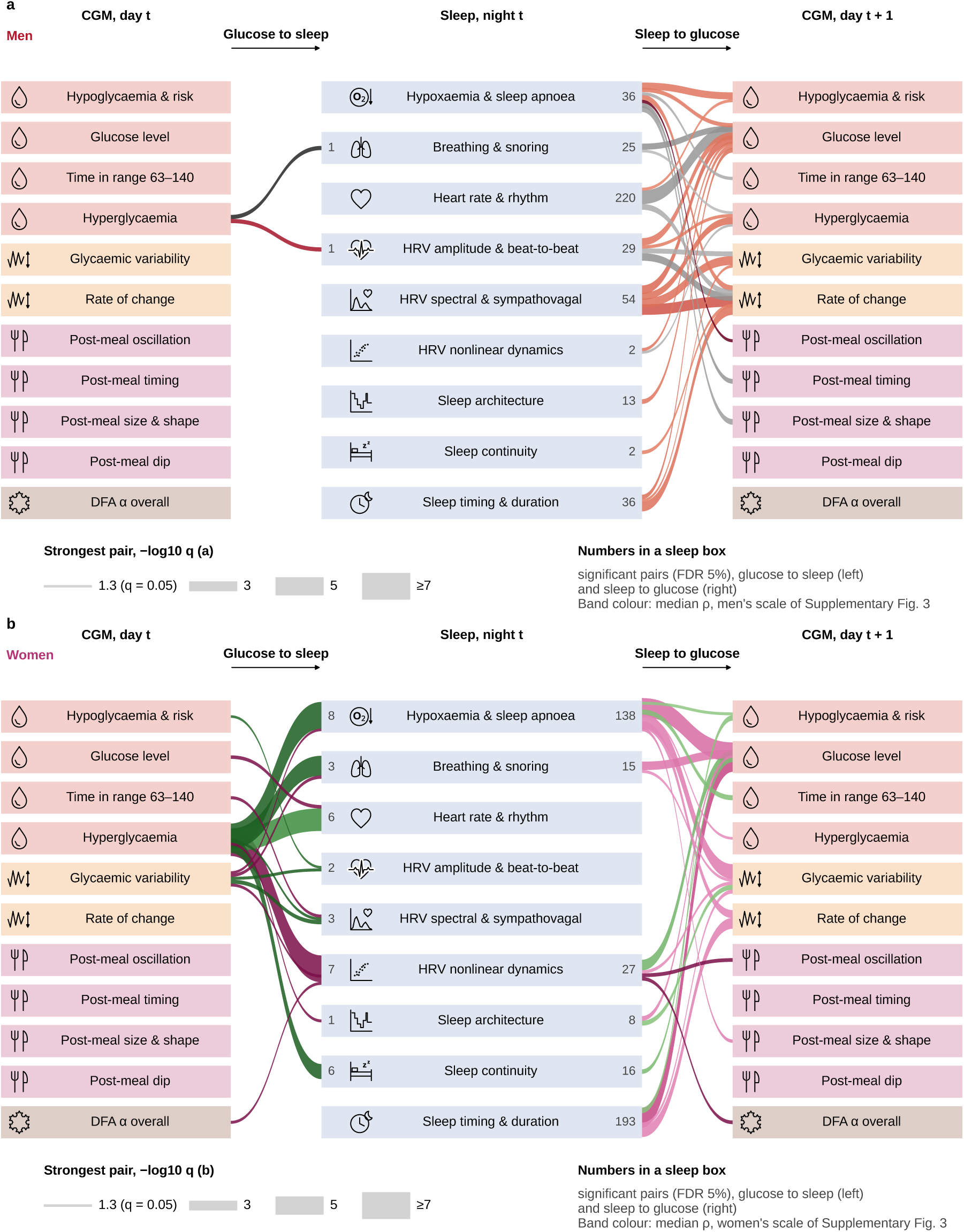
Cross-lagged sleep and glucose associations in men and women. The family-level Sankey of Fig. 3b for men (**a**) and women (**b**), from hybrid within-person cross-lagged models fitted in each sex, with sex dropped from the covariates and false discovery rate correction within each sex’s matrix. Glucose to sleep (left) is adjusted for the same sleep feature on night t − 1, and sleep to glucose (right) for the same CGM feature on day t; both directions are also adjusted for age, BMI, day of week, CGM sensor day, HSAT night index and each participant’s mean of the predictor and of the lagged outcome. Glucose to sleep: 2 of 38,156 feature pairs are significant in men (median 1,229 nights from 938 participants per pair) and 36 of 38,172 in women (1,375 nights from 1,037 participants), in 2 and 16 groups. Sleep to glucose: 417 of 38,251 pairs are significant in men (4,438 nights from 2,102 participants; 27 groups) and 397 of 38,251 in women (4,779 nights from 2,309 participants; 20 groups). The asymmetry of Fig. 3b holds in both sexes but is weaker in women, in whom daytime glucose is also followed by changes in several sleep families the next night. Link width is −log_10_ q of the group’s strongest pair, on the scale of Fig. 3b; link colour is the median *ρ* of its significant pairs, on the sex-specific scales of Extended Data Fig. 3. Numbers in the sleep boxes are the significant pairs in each direction. BMI, body mass index; CGM, continuous glucose monitoring; DFA *α*, scaling exponent of detrended fluctuation analysis; HRV, heart-rate variability; time in range 63–140, time with glucose between 63 and 140 mg/dL; *ρ*, partial Spearman correlation coefficient.

## Supplementary information

**Supplementary Fig. 1.**
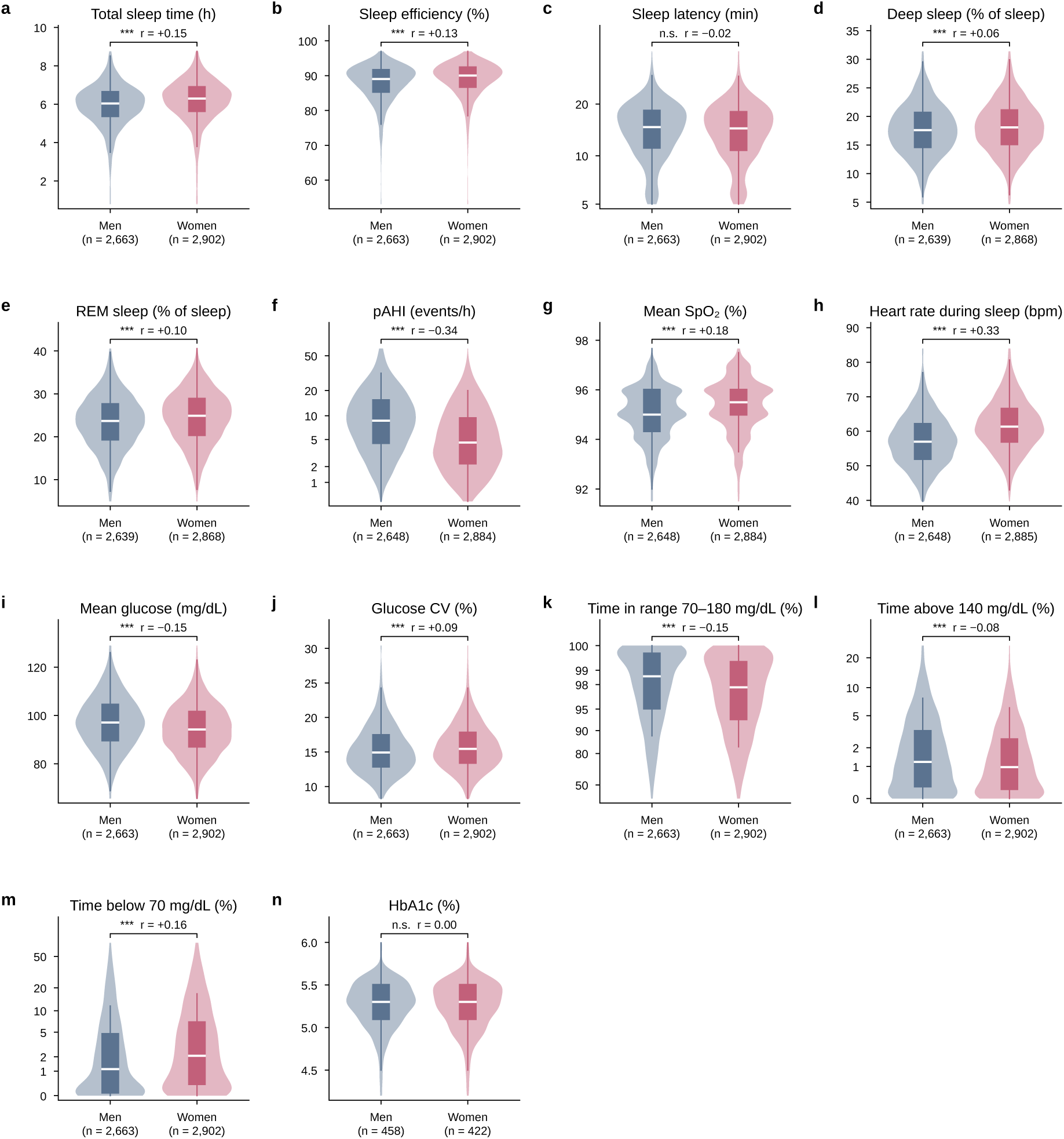
Men have a higher pAHI and a lower heart rate during sleep; women have slightly lower glucose. Each participant’s mean over nights for total sleep time (**a**), sleep efficiency (**b**), sleep latency (**c**), deep sleep (**d**) and REM sleep (**e**) as a percentage of sleep, pAHI (**f**), mean SpO_2_ (**g**) and heart rate during sleep (**h**), and, over the monitoring period, mean glucose (**i**), glucose coefficient of variation (**j**), time in range 70–180 mg/dL (**k**), time above 140 mg/dL (**l**), time below 70 mg/dL (**m**) and HbA1c (**n**), in 2,663 men and 2,902 women (n under each group is the number with a value). Violins show the density; boxes show the median and interquartile range, with whiskers to 1.5 × the interquartile range. Sleep latency, pAHI and time above 140 and below 70 mg/dL are drawn on a log(x + 1) axis and time in range on a reversed log(101 − x) axis, and each y axis spans the 0.2nd–99.8th percentile. Brackets give the two-sided Mann–Whitney U test, Benjamini–Hochberg corrected across the 14 panels (***q < 0.001; n.s., q ≥ 0.05), and the rank-biserial correlation r (positive when values are higher in women). CV, coefficient of variation; HbA1c, glycated haemoglobin; pAHI, peripheral apnoea–hypopnoea index; REM, rapid eye movement; SpO_2_, peripheral oxygen saturation.

**Supplementary Fig. 2.**
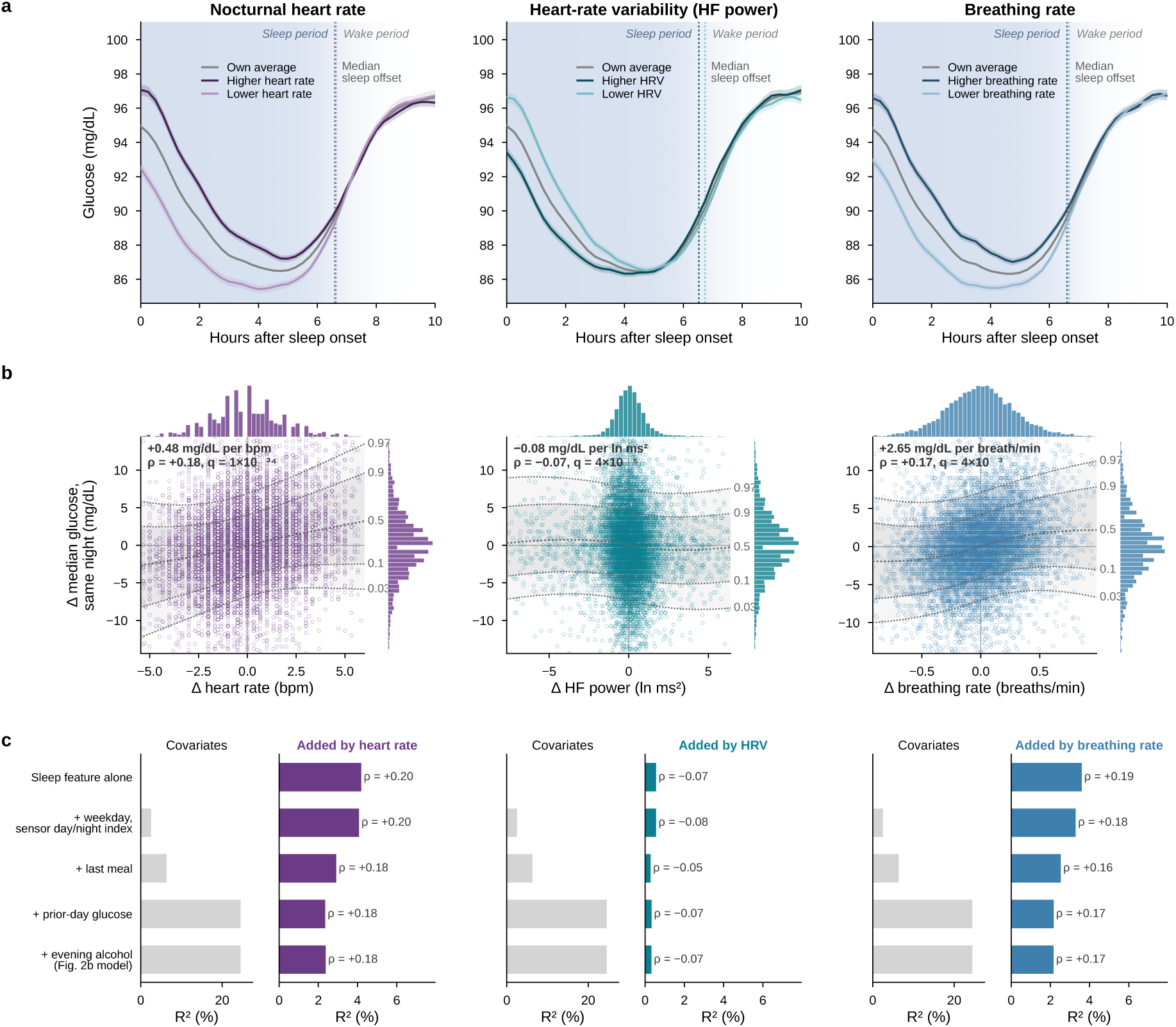
On nights with higher heart rate, lower pulse rate variability or faster breathing than usual, nocturnal glucose is higher. Columns show nocturnal heart rate (left), high-frequency power of pulse rate variability (middle) and breathing rate (right). Participants with at least two nights with usable overnight glucose are included (10,632–11,142 nights from 4,144–4,317 participants). **a**, Glucose from sleep onset on nights in the top third (dark shade) and bottom third (light shade, in the feature’s colour as in Extended Data Fig. 2) of each feature relative to the participant’s own average, and the participants’ own average over all their nights (grey). Coloured lines are the own average plus the group’s mean deviation from it; shaded bands are 95% confidence intervals of that deviation from 1,000 participant-bootstrap resamples. The blue background shows the share of nights still asleep and the white background the wake period. Dotted lines in the group colours mark each group’s median sleep offset. **b**, Every night: the feature’s deviation from the participant’s own mean against the deviation of that night’s median glucose. Dotted lines are the 3rd, 10th, 50th, 90th and 97th expectiles, and grey bands span the 10th–90th and 3rd–97th expectiles. The slope is from a robust (Huber) linear fit. Axes are trimmed to the 1st–99th percentiles for display, with histograms of each axis alongside. *ρ* and q are the within-person partial Spearman correlation and Benjamini–Hochberg false discovery rate of Fig. 2b. **c**, Nested within-person linear models of the same statistic, with covariates added in turn, on the nights that have every covariate (8,131–8,482 nights from 3,238–3,364 participants). Grey bars show the variance in night mean glucose explained by the covariates (sensor day/night index: CGM sensor day and HSAT night index), and coloured bars the additional variance explained by the sleep feature, with its partial Spearman *ρ*. The final step is the Fig. 2b model. HF, high frequency; HRV, heart-rate variability (here pulse rate variability derived from the PAT signal); ln, natural logarithm; PAT, peripheral arterial tone; q, Benjamini–Hochberg false discovery rate; R^2^, variance explained; Δ, deviation from the participant’s own mean; *ρ*, partial Spearman correlation coefficient.

**Supplementary Fig. 3.**
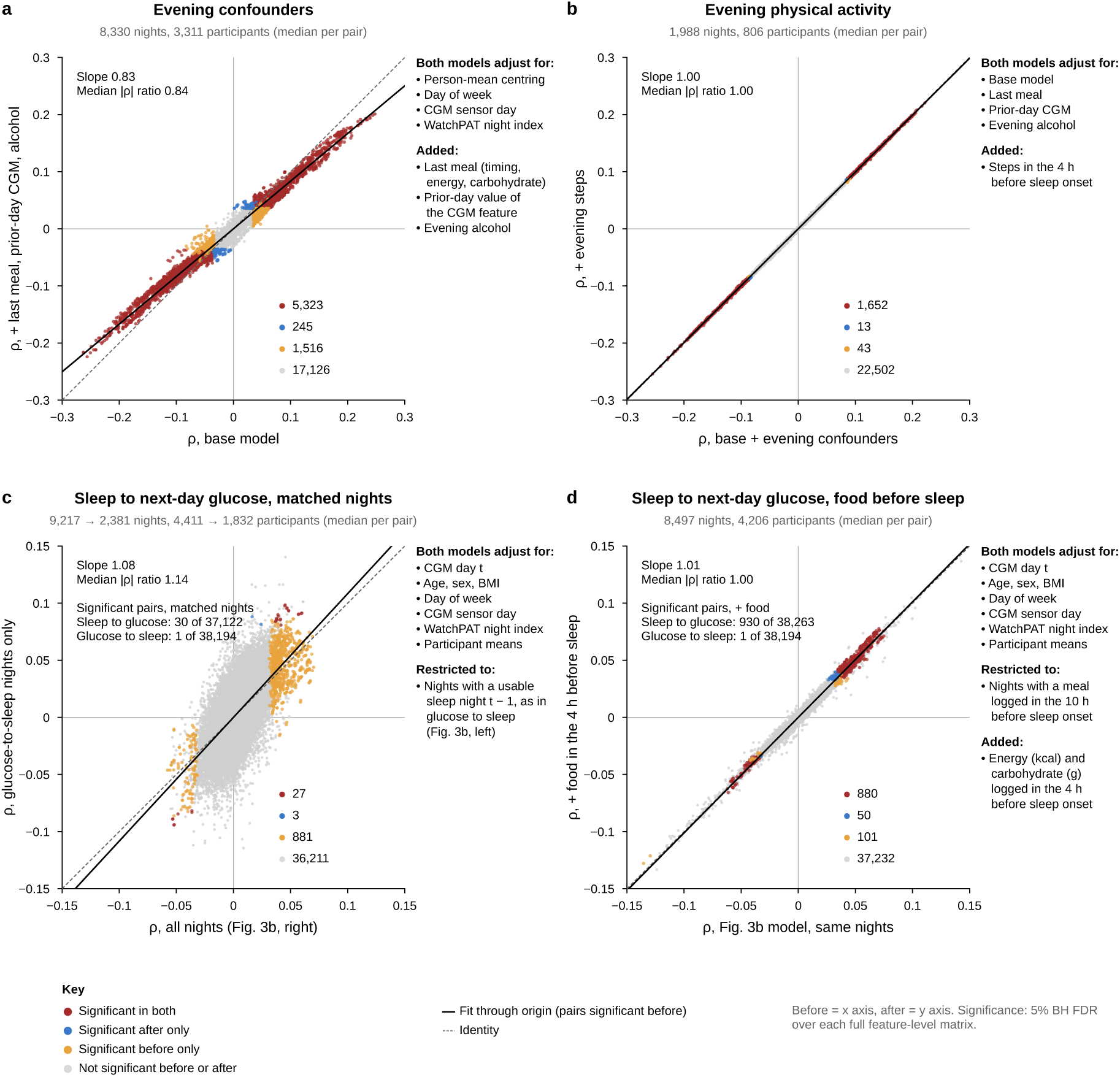
Within-person associations are robust to evening confounders, physical activity, sample size and food eaten before sleep. In a and b, each point is one sleep–CGM pair from Fig. 2b (n = 24,210 pairs), showing its within-person partial Spearman *ρ* before (x axis) and after (y axis) adjustment, on the same nights. The base model compares each participant with their own average, so stable characteristics such as age, sex and BMI are already accounted for. It also adjusts for day of week, CGM sensor day and HSAT night index. **a**, The base model compared with the model that also adjusts for the last meal before sleep (timing, energy and carbohydrate content), the same CGM feature on the preceding day and evening alcohol (median 8,330 nights from 3,311 participants per pair). **b**, In participants with wearable step data, the model in **a** compared with the same model plus steps in the 4 h before sleep onset (median 1,988 nights from 806 participants per pair). Dark red points are pairs significant in both models, blue points are significant only after adjustment, orange points are significant only before adjustment, and grey points are significant in neither (5% Benjamini–Hochberg false discovery rate). The solid black line is a least-squares fit through the origin over pairs significant before adjustment, and the dashed line is identity. **c**, Sleep on night t and glucose on day t + 1 (the right side of Fig. 3b, n = 37,122 pairs estimable in both samples), on all nights (x axis; median 9,217 nights from 4,411 participants per pair) and on only the nights used for glucose to sleep, those with a usable sleep night t − 1 (y axis; median 2,381 nights from 1,832 participants). The model is that of Fig. 3b, and false discovery rate correction is over each full matrix. On the matched nights, 30 sleep-to-glucose pairs remain significant, compared with 1 of 38,194 glucose-to-sleep pairs, so the asymmetry in Fig. 3b is not explained by the larger sample of the sleep-to-glucose direction. Most pairs lose significance only through the fourfold smaller sample, because their *ρ* is largely preserved. **d**, Sleep on night t and glucose on day t + 1 (Fig. 3b model) on nights with at least one meal logged in the 10 h before sleep onset (10,988 of 13,395 nights; median 8,497 nights from 4,206 participants per pair), without (x axis) and with (y axis) adjustment for the total energy and carbohydrate logged in the 4 h before sleep onset. On these nights, 981 sleep-to-glucose pairs are significant without and 930 with the food adjustment; 880 are significant in both, and the one glucose-to-sleep pair stays significant (1 of 38,194). On all nights (Fig. 3b), 908 sleep-to-glucose pairs are significant. Slopes are 0.83 in **a**, 1.00 in **b**, 1.08 in **c** and 1.01 in **d**, and no pair significant in both models changes sign in any panel. BH FDR, Benjamini–Hochberg false discovery rate; BMI, body mass index; CGM, continuous glucose monitoring; *ρ*, partial Spearman correlation coefficient.

**Supplementary Fig. 4.**
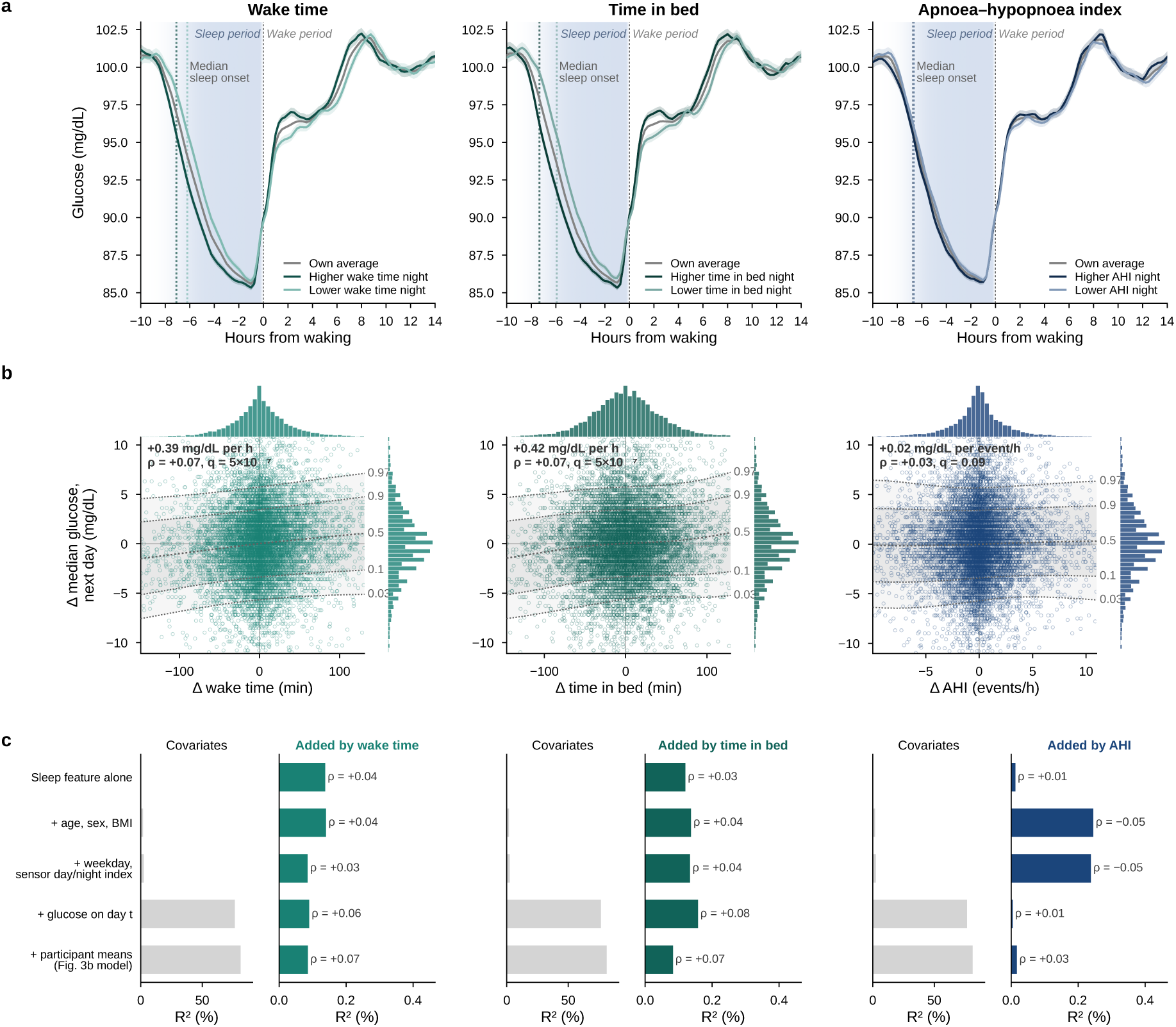
After nights with a later wake time or longer time in bed than usual, glucose is higher the next day, whereas apnoea severity shows no such association. Columns show wake time (left), time in bed (middle) and peripheral apnoea–hypopnoea index (pAHI; right) on night t (10,571–10,659 nights from 4,118–4,149 participants). **a**, Glucose from 10 h before to 14 h after waking, after nights in the top third (dark shade) and bottom third (light shade) of each feature relative to the participant’s own average, with the own average in grey. Lines, bands and background are as in Supplementary Fig. 2a. Dotted lines in the group colours mark each group’s median sleep onset, and the dashed grey line marks waking. **b**, As in Supplementary Fig. 2b, for the median glucose of the following day (waking to the next sleep onset). *ρ* and q are from the cross-lagged model of Fig. 3b (sleep to glucose). **c**, Nested linear models of the Fig. 3b statistic, with covariates added in turn (9,355–9,434 nights from 4,435–4,467 participants). The final step is the Fig. 3b model. Glucose on day t explains most of the variance in day t + 1 glucose, so the variance added by the sleep feature is shown on its own scale. AHI, apnoea–hypopnoea index (here the peripheral AHI, pAHI); BMI, body mass index; q, Benjamini–Hochberg false discovery rate; R^2^, variance explained; Δ, deviation from the participant’s own mean; *ρ*, partial Spearman correlation coefficient.

**Supplementary Fig. 5.**
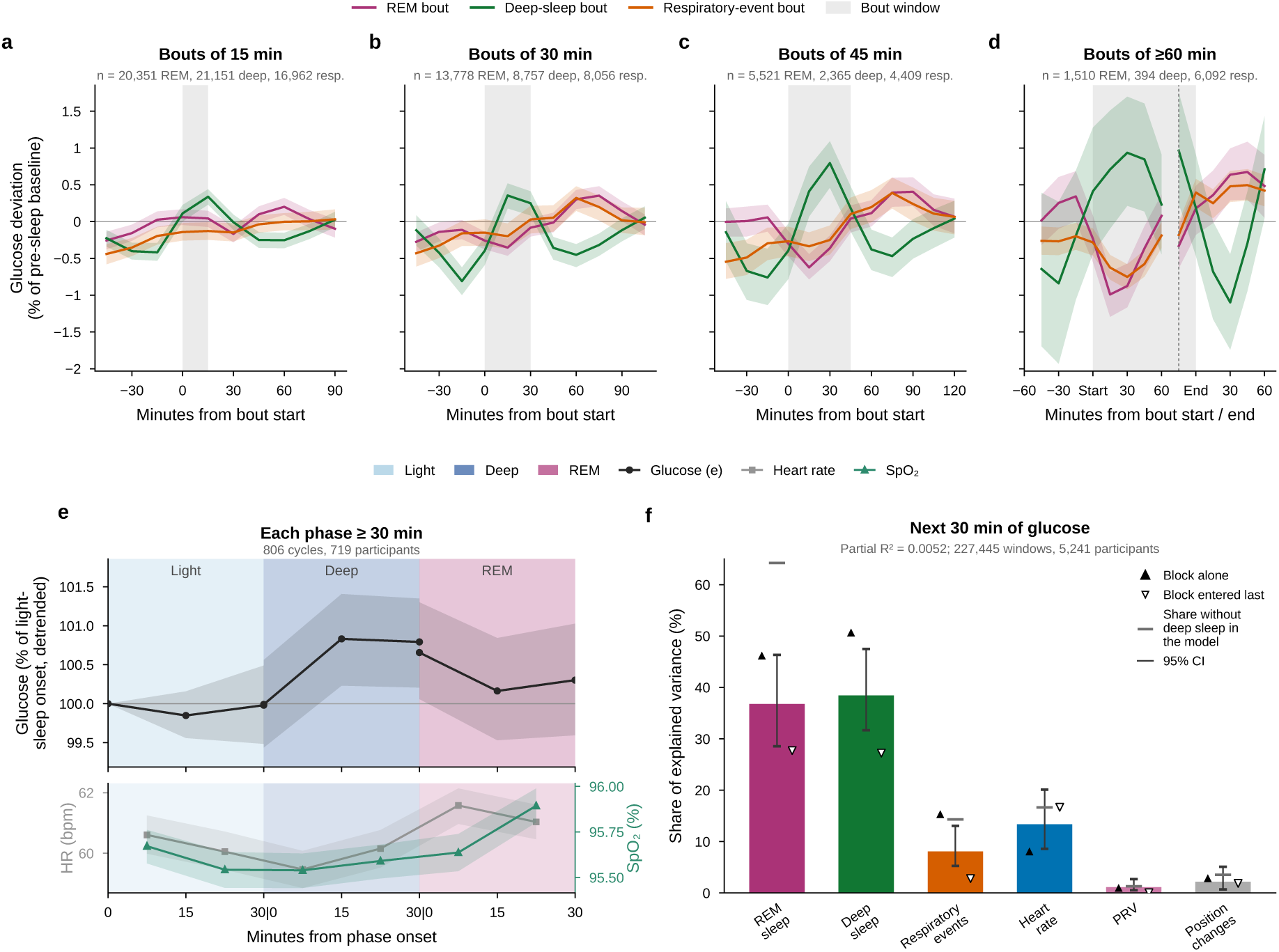
Glucose around sleep-stage bouts and across sleep cycles, and the 30-min attribution. **a–d**, Glucose deviation from the night’s mean and time-of-night trend (percentage points of the pre-sleep baseline) around REM bouts (magenta), deep-sleep bouts (green) and respiratory-event bouts (orange) lasting 15 min (**a**), 30 min (**b**), 45 min (**c**) and 60 min or longer (**d**); the number of bouts is given above each panel. Grey shading marks the bout; in **d**, curves are aligned to bout start (left) and bout end (right). Lines are means across participants of participant means. In bouts of 60 min or longer, the REM dip at +15 min (−0.99 points) and the respiratory dip at +30 min (−0.75 points) lie outside 500 within-night permutations of bout placement (empirical P = 0.002 for both); no permutation test was run for deep-sleep bouts. **e**, Glucose across light → deep → REM sleep cycles in which each phase lasted at least 30 min (806 cycles in 780 nights from 719 participants), with the first 30 min of each phase aligned to its own onset. Glucose is a percentage of the reading at light-sleep onset, after removing each night’s mean and time-of-night trend. The lower strip shows heart rate (grey squares, left axis) and SpO_2_ (green triangles, right axis) as 15-min means. **f**, Shapley decomposition of the change in glucose over the next 30 min (227,445 windows from 5,241 participants), drawn as in Fig. 4d. The model’s partial R^2^ is 0.0052, and 0.0038 without deep sleep (grey dashes). REM sleep explained 36.8% and deep sleep 38.4% of the explained variance. Bands and error bars are 95% CIs from 1,000 participant-bootstrap resamples. CI, confidence interval; HR, heart rate; n, number of bouts; PRV, pulse rate variability; REM, rapid eye movement; resp., respiratory-event bouts; SpO_2_, peripheral oxygen saturation.

**Supplementary Fig. 6.**
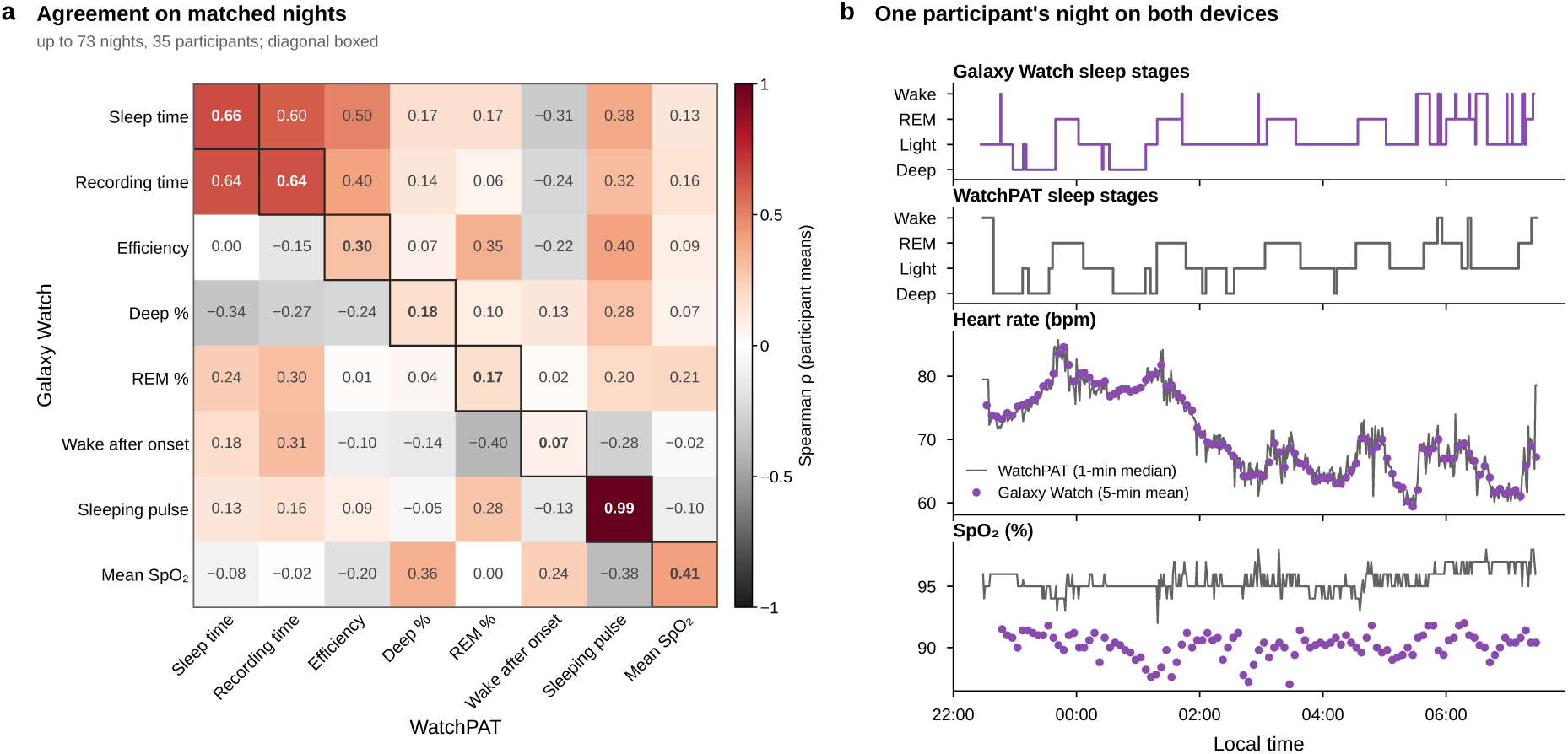
Sleep features from the Galaxy Watch and the WatchPAT™ (HSAT) agree for pulse and sleep duration, but only weakly for sleep stages. Nights recorded by both devices were matched when the two recordings overlapped by at least 3 h and by at least half of each recording; ambiguous matches were removed (73 nights from 35 participants of the Galaxy Watch subcohort). **a**, Spearman correlations between participants’ means over their matched nights, Galaxy Watch features (rows) against HSAT features (columns); the boxed diagonal compares like with like. Sleeping pulse agreed closely (*ρ* = 0.99; 60 nights, 31 participants; Galaxy Watch 0.43 bpm higher on average), sleep and recording time moderately (*ρ* = 0.66 and 0.64), and mean SpO_2_, efficiency, deep and REM percentages and wake after sleep onset weakly (*ρ* = 0.07–0.41). Sleep efficiency was 5.35 percentage points higher on the Galaxy Watch (95% CI 3.73 to 7.12). A high correlation does not rule out a systematic offset between devices; signed and absolute differences for all 37 matched features are given in the Supplementary Data. **b**, One participant’s matched night on a shared local clock: sleep stages from the Galaxy Watch and from the HSAT (hypnograms), then heart rate and SpO_2_ from both devices. The lines are 1-min medians of the 1-Hz WatchPAT™ signals and the dots are the Galaxy Watch’s 5-min means, drawn at the centre of each bin. Heart rate tracks closely between the devices, while the Galaxy Watch reads SpO_2_ about 5 points lower on this night. bpm, beats per minute; CI, confidence interval; REM, rapid eye movement; SpO_2_, peripheral oxygen saturation; *ρ*, Spearman correlation coefficient.

**Supplementary Fig. 7.**
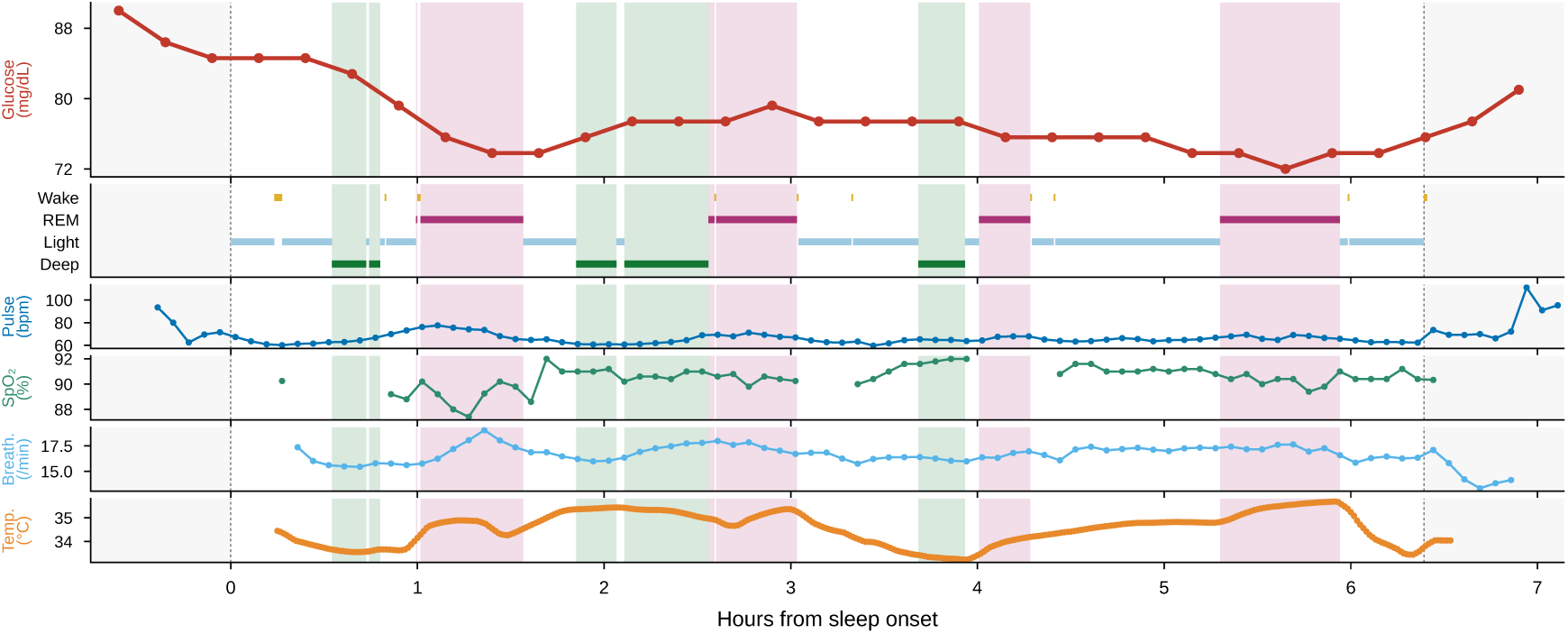
Glucose and sleep physiology across one Galaxy Watch night. One participant’s Galaxy Watch night (sleep period 6.4 h), from 45 min before sleep onset to 45 min after sleep offset (dotted lines): CGM glucose (red; readings every 15 min, shifted by the 10-min sensor lag), the watch hypnogram, then pulse, SpO_2_ and breathing rate (the watch’s 5-min means, drawn at the centre of each bin; gaps are left open) and wrist temperature. Deep-sleep (green) and REM (pink) bouts are shaded through every row. The night was chosen to illustrate the pattern in Fig. 5c (Methods), so it illustrates the averages rather than adding evidence for them. CGM, continuous glucose monitoring; REM, rapid eye movement; SpO_2_, peripheral oxygen saturation.

**Supplementary Table 1.** Characteristics of the Galaxy Watch subcohort. Participants meeting the criteria of Extended Data Fig. 1 (66 of 115 with paired Galaxy Watch and CGM data). Values are mean ± s.d. [number of participants with a measurement] unless given as median (IQR). Sleep values average each participant’s watch nights; glucose values are computed over the whole CGM recording. CGM monitoring hours count 15-min readings × 0.25. None of the 66 participants had paired watch and CGM recordings at two visits at least 2 years apart.

| **Characteristic** | **All (n = 66)** | **Men (n = 37)** | **Women (n = 29)** |
|---|---|---|---|
| Age at first watch night, years | 52.7 ± 6.7 [66] | 52.3 ± 5.8 [37] | 53.2 ± 7.8 [29] |
| BMI, kg/m<sup>2</sup> | 26.5 ± 4.3 [66] | 26.5 ± 3.5 [37] | 26.4 ± 5.2 [29] |
| HbA1c, % | 5.2 ± 0.3 [40] | 5.2 ± 0.3 [26] | 5.3 ± 0.2 [14] |
| Watch nights linked to CGM, n | 555 | 304 | 251 |
| Nights per participant, median (IQR) | 9 (6–11) | 8 (6–11) | 10 (6–11) |
| Watch recording, total hours | 3,724 | 2,003 | 1,721 |
| CGM readings, n | 70,327 | 37,724 | 32,603 |
| CGM days per participant, median (IQR) | 12 (11–13) | 12 (9–13) | 13 (12–13) |
| CGM monitoring, total hours | 17,582 | 9,431 | 8,151 |
| Sleep duration, h | 6.1 ± 0.8 [66] | 6.0 ± 0.8 [37] | 6.3 ± 0.7 [29] |
| Sleep efficiency, % | 92.8 ± 3.3 [66] | 92.8 ± 3.1 [37] | 92.8 ± 3.5 [29] |
| Deep sleep, % | 15.6 ± 4.9 [66] | 14.9 ± 5.3 [37] | 16.4 ± 4.2 [29] |
| REM sleep, % | 21.8 ± 5.0 [66] | 22.4 ± 5.5 [37] | 20.9 ± 4.2 [29] |
| Sleeping pulse, bpm | 63.2 ± 7.9 [60] | 61.3 ± 8.0 [32] | 65.3 ± 7.3 [28] |
| Overnight SpO<sub>2</sub>, % | 94.7 ± 1.8 [46] | 94.8 ± 1.6 [24] | 94.6 ± 2.0 [22] |
| Sleeping breathing rate, breaths/min | 14.5 ± 1.6 [51] | 14.3 ± 1.6 [26] | 14.7 ± 1.6 [25] |
| Wrist temperature, °C | 34.3 ± 0.6 [51] | 34.2 ± 0.7 [26] | 34.5 ± 0.4 [25] |
| Mean glucose, mg/dL | 98.6 ± 6.1 [66] | 98.4 ± 6.4 [37] | 99.0 ± 5.7 [29] |
| Glucose coefficient of variation, % | 15.4 ± 3.6 [66] | 14.8 ± 3.8 [37] | 16.2 ± 3.2 [29] |
| Time 70–180 mg/dL, % | 99.3 (98.2–99.8) | 99.4 (98.6–100.0) | 98.9 (97.2–99.6) |
| Time above 140 mg/dL, % | 1.6 (0.5–3.7) | 1.4 (0.2–2.5) | 2.1 (1.0–3.8) |
| Time below 70 mg/dL, % | 0.6 (0.0–1.8) | 0.4 (0.0–1.4) | 1.0 (0.2–2.6) |

## Notes

### Author Declarations

The study was approved by the Institutional Review Board (IRB) of the Weizmann Institute of Science (Reference number: 1719-1), and all participants gave informed consent.

